# Automated 3D cephalopelvic biometry at term from 0.55T fetal MRI

**DOI:** 10.64898/2026.12.20.26371045

**Authors:** Yagmur Gerek, Alena Uus, Simi Bansal, Hadi Waheed, Vanessa Kyriakopoulou, Kamilah St Clair, Sara Neves Silva, Jordina Aviles Verdera, Dimitris Siassakos, Anna David, Manju Chandiramani, Joseph V. Hajnal, Lisa Story, Jana Hutter, Mary A. Rutherford

**Author notes:** Corresponding author: Mary A. Rutherford *e-mail:* (Mary A. Rutherford). Joint first authors: Yagmur Gerek and Alena Uus.

## Abstract

Cephalopelvic disproportion (CPD) is difficult to anticipate before labour, as fetopelvic compatibility depends on the complex three-dimensional (3D) relationship between the fetal head and maternal pelvis, which conventional, predominantly manual pelvimetry does not capture. We present a fully automated framework for 3D cephalopelvic biometry in pregnant women undergoing T2-weighted 0.55T fetal magnetic resonance imaging (MRI) at term. A consensus-defined protocol comprises 45 measurements characterising maternal pelvic dimensions, fetal head anatomy, and their relative position and orientation. The framework combines multi-label segmentation with anatomy-specific multi-atlas landmark propagation, using surface-aware registration and anatomy-constrained refinement for the pelvis, and pose normalisation followed by intensity-based registration for the fetal head. Stage-wise quality control, normative centiles derived from 367 subjects and an interactive interface support review of the results. On 40 held-out cases, mean landmark localisation errors were 5.6 mm for the pelvis and 5.2 mm for the fetal head, with no landmark rated as a failure by expert review. Derived measurements had a median relative error of about 2%, and 37 of 44 numerical measurements reached an intraclass correlation coefficient of at least 0.75. Processing took about one minute per case. The framework enables standardised and scalable 3D assessment of fetopelvic anatomy, providing a quantitative foundation for future studies of CPD and birth outcomes.

## 1. Introduction

Cephalopelvic disproportion (CPD) describes a mechanical incompatibility between the fetal head and the maternal bony pelvis that impedes fetal descent and vaginal delivery. Although CPD is conventionally associated with a mismatch in fetal and pelvic dimensions, the underlying biomechanics depend on a more complex interaction between pelvic morphology, fetal head size, orientation and flexion, and progression through the birth canal. An unfavourable fetopelvic relationship can result in prolonged or obstructed labour, increasing the likelihood of maternal and neonatal morbidity and emergency operative birth (Ami et al., 2023).

Reliable antenatal identification of CPD nevertheless remains an unresolved clinical problem. Pelvimetry may be performed by clinical examination or using sonography, computed tomography or magnetic resonance imaging (MRI). Evidence supporting the use of conventional X-ray pelvimetry to guide mode-of-birth decisions remains limited (Pattinson et al., 2017). Similarly, MRI-based pelvic dimensions and conventional cephalopelvic indices have shown limited predictive value for labour outcomes (Jaufuraully et al., 2022; Zaretsky et al., 2005). These measures primarily characterise anatomical dimensions without explicitly accounting for the relative three-dimensional (3D) configuration of the fetal head within the maternal pelvis. MRI-based childbirth simulation suggests that modelling this interaction may provide additional information beyond conventional pelvimetry (Ami et al., 2023).

Furthermore, MRI-based cephalopelvic assessment remains predominantly manual, relying on measurements from selected two-dimensional (2D) image planes or interaction with 3D anatomical models (Jaufuraully et al., 2022; Li et al., 2018). This makes assessment time-consuming, observer-dependent and difficult to scale to the large cohorts needed to investigate associations between fetopelvic anatomy and labour outcomes.

Recent developments in fetal MRI provide opportunities for automated 3D assessment of both fetal and maternal anatomy within a common spatial coordinate system, without exposure to ionising radiation. Fetal imaging at 0.55T has demonstrated sufficient image quality for anatomical and quantitative assessment, and its wider bore improves comfort and accessibility for women in late pregnancy (Verdera et al., 2023; Ponrartana et al., 2023). Motion-corrected slice-to-volume reconstruction compensates for fetal and maternal motion during the examination, combining rapidly acquired 2D stacks into isotropic 3D volumes suitable for quantitative anatomical analysis (Uus et al., 2020). This is particularly relevant at low field, where combining multiple acquisitions can improve the signal-to-noise ratio (SNR) and effective spatial resolution (Uus et al., 2025a; Joshi et al., 2026).

Automated 3D cephalopelvic assessment nevertheless presents several methodological challenges. First, pelvic landmarks are often defined by subtle geometric features on bone surfaces. The intrinsically low signal intensity of cortical bone on conventional MRI (Florkow et al., 2022), combined with reduced SNR at low field, complicates their localisation from image appearance alone. Direct landmark detection also requires landmark-specific training annotations, limiting the extensibility of the measurement protocol. Second, substantial variation in fetal head orientation complicates landmark localisation by introducing large spatial misalignments between subjects. Third, standardised 3D biometric definitions are needed to quantify relative fetopelvic position, orientation and presenting geometry. Finally, large-scale automated analysis requires mechanisms for flagging potentially problematic outputs for inspection.

This work substantially extends our preliminary conference paper (Uus et al., 2025b), which introduced direct deep learning-based localisation of 18 landmarks to derive 12 conventional biometric measurements and a composite cephalopelvic index in term pregnancy. We replace direct landmark detection with segmentation-guided multi-atlas landmark localisation, incorporate relative fetopelvic measurements, and introduce quality control, normative scoring and interactive reporting, supported by an expanded quantitative and methodological evaluation.

### The main contributions are

- We define, through clinical consensus, a 3D cephalopelvic biometry protocol comprising 15 anatomical labels, 42 landmarks and 45 measurements, including fetal head station, rotation and presenting cross-section relative to the maternal pelvis.
- We propose an extensible segmentation-guided multi-atlas landmark localisation framework, with surface-aware registration and anatomy-constrained refinement for the pelvis, and pose normalisation followed by intensity-based registration for the fetal head.
- We evaluate the framework on 40 held-out cases, including quantitative assessment, expert visual rating, ablation study and analysis of landmark error propagation to the derived measurements.
- We introduce stage-wise, rule-based quality-control flags, descriptive normative centiles derived from 367 subjects, and an interactive research interface for reviewing anatomical landmarks, measurements and quality-control outputs.

## 2. Related work

### MRI-based cephalopelvic assessment

MR pelvimetry provides established dimensions of the pelvic inlet, midpelvis and outlet, with good reproducibility for the main diameters (Keller et al., 2003). However, their associations with labour outcomes remain heterogeneous (Jaufuraully et al., 2022; Zaretsky et al., 2005). Studies investigating the fetopelvic relationship more directly include childbirth simulation using manually segmented 3D models (Ami et al., 2023, 2011), semi-manual 3D reconstruction of maternal and fetal anatomy (Li et al., 2018), and machine learning-based delivery-mode prediction using software-derived 3D parameters (Jiang et al., 2026). These studies support joint 3D assessment, but their reliance on manual segmentation or interaction limits scalability.

### Automated fetal and pelvic MRI analysis

Deep learning has enabled automated segmentation, parcellation and biometry in motion-corrected fetal MRI, but existing methods primarily focus on fetal anatomy rather than its spatial relationship with maternal structures (Luis et al., 2026; Uus et al., 2026a,b). Outside pregnancy, automated MRI pelvimetry has been demonstrated for rectal cancer surgery planning through localisation of five pelvic landmarks on sagittal MRI (Baltus et al., 2025). Our previous work introduced automated maternal pelvic and fetal head biometry at 0.55T using direct deep learning-based localisation (Uus et al., 2025b). Extending this approach requires additional landmark annotations across the training dataset and retraining of the detection networks.

### Landmark localisation by detection and by registration

Learning-based landmark detection is commonly formulated as heatmap regression, optionally constrained by the spatial configuration of landmarks (Payer et al., 2019). Registration-based approaches instead propagate atlas landmarks through dense anatomical correspondence, estimated using classical diffeomorphic methods or learning-based frameworks such as VoxelMorph (Avants et al., 2008; Balakrishnan et al., 2019). Multi-atlas fusion can improve robustness to individual registration errors (Iglesias and Sabuncu, 2015). Additional landmarks can be introduced through atlas annotation without retraining landmark-specific detection networks.

Registration-based landmark propagation has previously been demonstrated for CT-based obstetric pelvimetry using 3D pelvic surface models (Hêches et al., 2024) and for automated craniofacial biometry in fetal MRI (Matthew et al., 2024). However, its application to fully automated joint cephalopelvic biometry in low-field fetal MRI remains largely unexplored.

The maternal pelvis and fetal head present distinct registration challenges. Pelvic landmarks often lack distinctive local intensity features, motivating the use of anatomical segmentations to establish correspondence. In contrast to the relatively consistent orientation of the maternal pelvis across acquisitions, the fetal head exhibits substantial inter-subject variation in pose. Large initial rotational differences between atlas and target images can compromise deformable registration and subsequent landmark propagation, motivating initial rigid or affine alignment, as employed in learning-based fetal brain registration (Li et al., 2025). These considerations motivate anatomy-specific registration strategies for the two anatomical regions.

## 3. Methods

### 3.1 Study cohort, MRI acquisition and reconstruction

Fetal MRI data were acquired at St Thomas’ Hospital, London, UK, as part of the MiBirth study (REC: 23/LO/0685; https://www.mibirthstudy.com), which investigates antenatal factors associated with mode of birth using 0.55T MRI in late pregnancy. All participants gave written informed consent. MRI was performed on a 0.55T clinical system (MAGNETOM Free.Max, Siemens Healthineers, Germany), with participants positioned in a supported tilt of approximately 45° using a wedge, to improve maternal comfort and avoid aortocaval compression, and scanned using a six-element blanket coil and a nine-element spine coil. Each examination included eight T2-weighted single-shot turbo spin-echo (ssTSE) stacks (Aviles et al., 2022), including five whole-uterus stacks (one axial, two coronal, two sagittal) covering the uterus, maternal pelvis and fetal head, and three fetal-brain stacks (TE 105–106 ms, in-plane resolution 1.48 × 1.48 mm, slice thickness 4.5 mm). The stacks were reconstructed into a single 1.5-mm isotropic 3D volume using an automated deformable slice-to-volume reconstruction (DSVR) pipeline in SVRTK with deep learning-based masking of the pelvis and uterus region (Uus et al., 2020), which took approximately 2 h per case.

The cohort comprised 419 scans of singleton, cephalic-presenting pregnancies in primigravid women with planned vaginal birth at the time of recruitment and known birth outcome. Women with a significant fetal anomaly that could interfere with labour were not recruited. Scans were included if the reconstructed MRI was of sufficient quality to visualise both the maternal pelvis and fetal head. The cohort had a mean gestational age at MRI of 37.5±1.1 weeks (range, 35.7–40.9 weeks), mean maternal age of 33.6±4.1 years, and mean maternal height of 165.9 ± 6.6 cm (Supplementary Fig. S1).

### 3.2. Formalisation of the cephalopelvic biometry protocol

Conventional cephalopelvic assessment relies on a few pelvic and fetal head measurements defined for radiographic or two-dimensional (2D) pelvimetry, which describe each anatomy in isolation and are difficult to reproduce on oblique or curved structures. Candidate measurements for a three-dimensional (3D) protocol were drawn from MR pelvimetry studies and reviews (Keller et al., 2003; Lockhart et al., 2008; Li et al., 2018; Liao et al., 2018; Li et al., 2023; Jaufuraully et al., 2026; Shams et al., 2023), standard obstetric definitions (Cunningham et al., 2022; Siccardi et al., 2023; Snijders and Nicolaides, 1994), intrapartum ultrasound measures of fetal head descent and rotation (Barbera et al., 2009; Youssef et al., 2013; Ghi et al., 2018; Bamberg et al., 2011) and published cephalopelvic indices (Magnin et al., 1975; Morgan et al., 1986; Korhonen et al., 2015; Pasquo et al., 2022).

The final protocol was agreed in consensus meetings between clinicians and researchers with expertise in fetal MRI and obstetrics (SB, AU, HW, YG, DS), in which candidate measurements were reviewed on example reconstructions covering the range of maternal anatomy and fetal head position in the cohort. A measurement was included if it was (i) clinically relevant to cephalopelvic proportion or fetal head position, (ii) defined by structures reliably visible on 0.55-T T2w MRI at term, (iii) reproducible in 3D, and (iv) computable from landmarks without manual input. Definitions based on a single 2D slice were reformulated in 3D as distances between landmarks, smooth curves through ordered landmarks and planes fitted to landmarks.

The protocol also defines the anatomical reference labels and landmarks on which the automated analysis is built (Fig. 1). For the fetal head, coarse intracranial regions that remain identifiable at 0.55 T were chosen instead of a full neuroanatomical parcellation. Labels and landmarks were annotated as 3D label maps in ITK-SNAP (Yushkevich et al., 2006) and 3D Slicer (Fedorov et al., 2012), with each landmark represented by a spherical label of 12 mm diameter, and landmark definitions were checked on additional cases for consistent identification. The resulting measurement set is presented in Section 4.1.

**Fig. 1.**
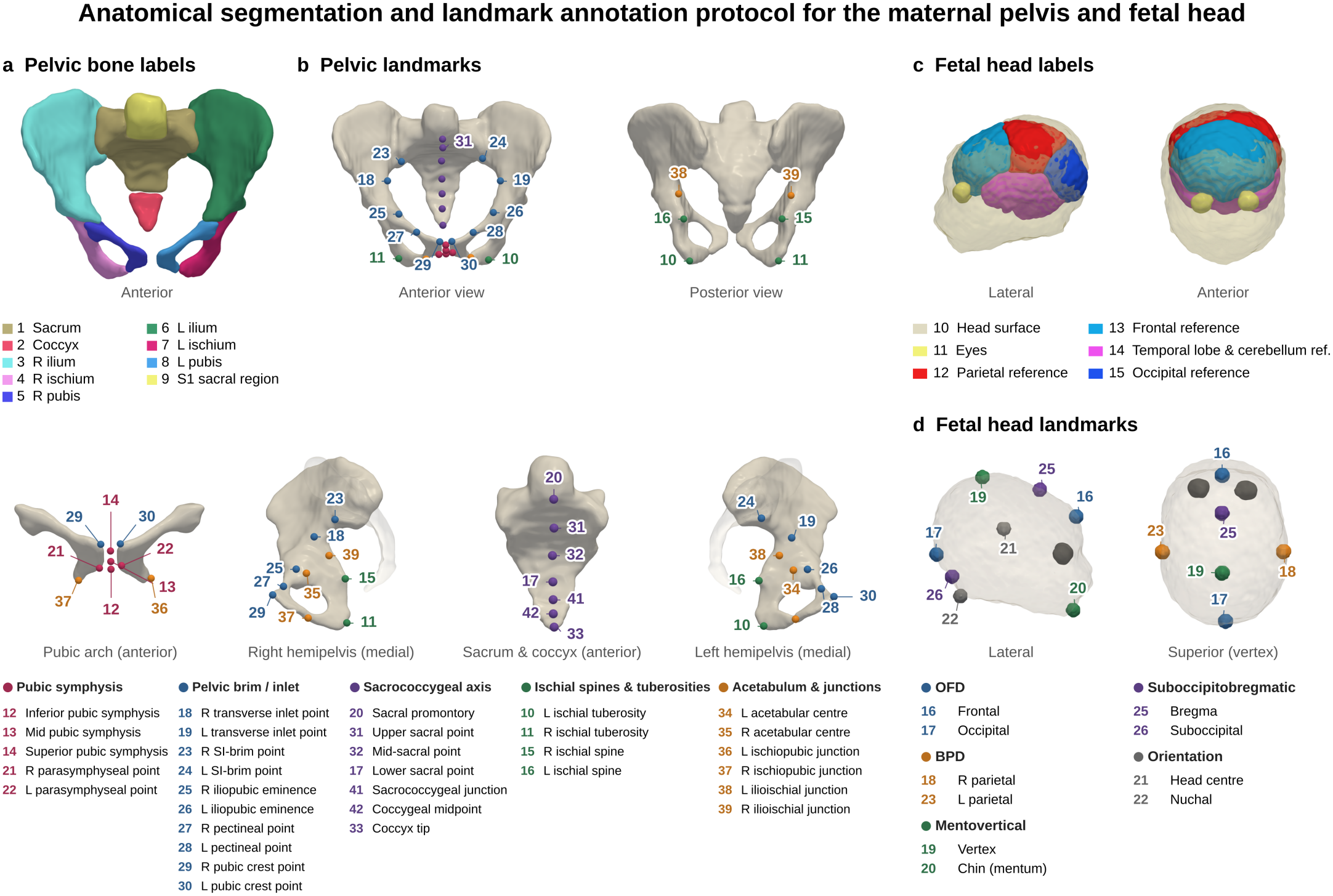
Segmentation and landmark annotation protocol. (a) 9 maternal pelvic bone labels. (b) 32 pelvic landmarks on six views, coloured by anatomical group. (c) 6 fetal head reference labels: head surface, eyes and four intracranial regions. (d) 10 fetal head landmarks, coloured by the diameter they define.

### 3.3. Reference annotations and held-out test dataset

Reference segmentations of the 15 anatomical labels were initialised with existing in-house models for the maternal pelvis and fetal head, trained with label propagation from high-field MRI, and every segmentation was then reviewed and manually refined in ITK-SNAP.

Reference landmarks were defined according to the consensus protocol (Section 3.2). They were placed manually on a reference subject, propagated to the other subjects with classical symmetric diffeomorphic registration (ANTs SyN) (Avants et al., 2008), independently of the proposed pipeline, and then reviewed and corrected in every case. For each anatomical region, five subjects, including the reference subject, were selected as atlases to capture multivariate morphological diversity and support robust landmark propagation in the automated localisation pipeline.

A test set of 40 cases with good reconstruction quality was held out to ensure reliable reference annotation, and was excluded from the training and validation of all networks. None of the atlas subjects were included in the test set. The reference annotations were used to evaluate segmentation, landmark localisation and biometric agreement.

### 3.4. Automated framework

The framework takes a single DSVR-reconstructed 3D T2-weighted volume and returns the 45 measurements of the protocol, together with stage-wise QC flags and normative centiles (Fig. 2). It relies on three networks trained for this task: a 15-label segmentation network and two anatomy-specific deformable registration networks (Table 1). The segmentation has two roles: it localises both anatomies for region-of-interest (ROI) extraction, and it provides the reference structures that guide landmark localisation. The maternal pelvis and fetal head are then processed in separate branches, because they differ in MR appearance and the fetal head moves independently of the pelvis. Pelvic landmarks are propagated from five atlases by label-based registration and constrained to the segmented bone surfaces. The fetal head is first rigidly pose-normalised, and its landmarks are then propagated from five atlases by intensity-based registration. Landmarks from both branches are mapped back to the original image coordinates, where pelvic and fetal head biometry and their relative position are computed. Each stage is paired with an automated QC step (Section 3.5).

**Fig. 2.**
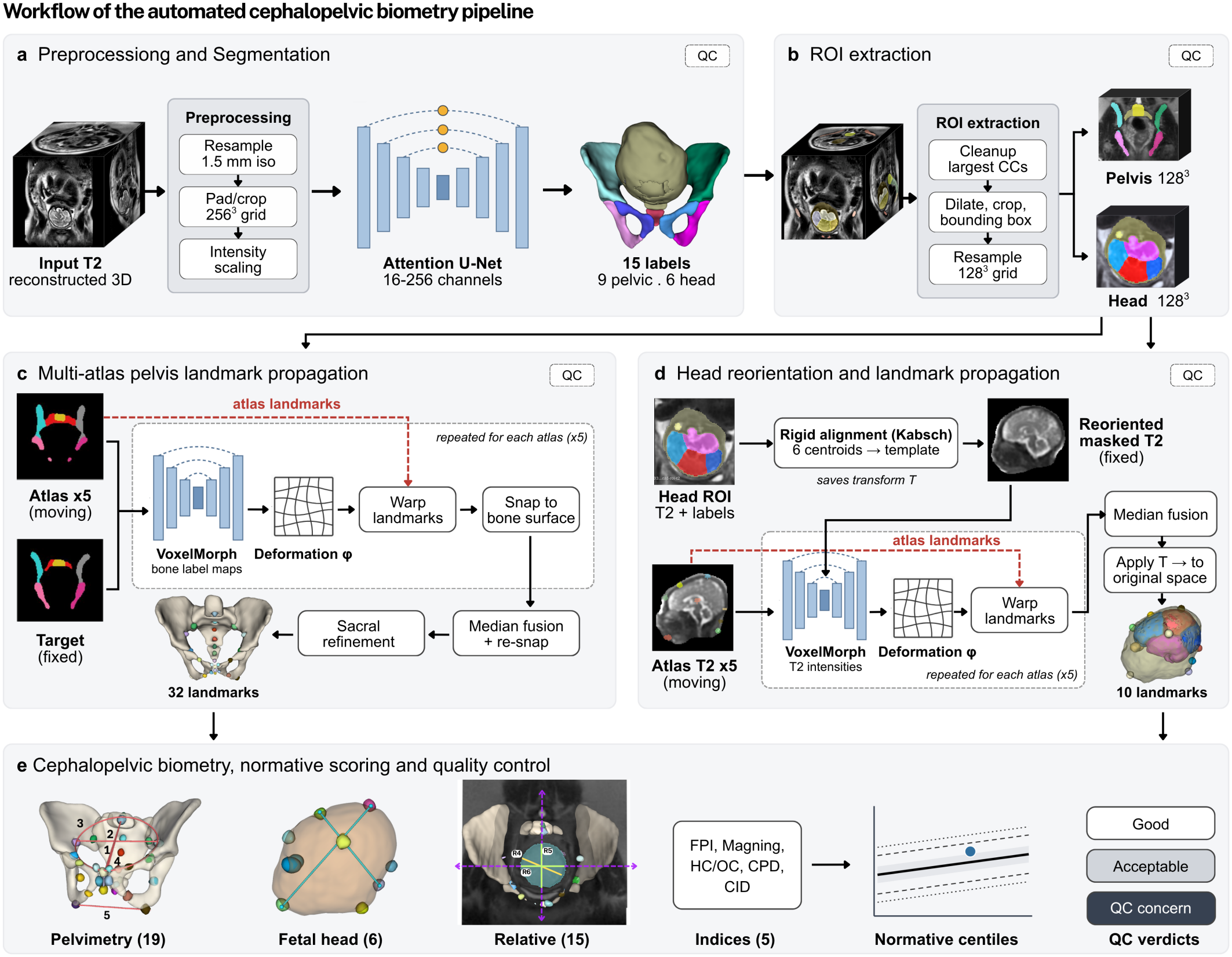
Overview of the proposed framework for automated cephalopelvic biometry from reconstructed 3D T2-weighted MRI: anatomical segmentation and ROI extraction, multi-atlas pelvic landmark localisation, fetal head pose normalisation and multi-atlas landmark localisation, biometry, automated quality control and reporting.

**Table 1.** Network architectures and training configurations for anatomical segmentation and for pelvic and fetal head registration. Pelvic registration was trained for 130 epochs and then fine-tuned for 60 epochs with the surface-distance loss. T2w = T2-weighted; NCC = normalised cross-correlation; val = validation.

|  | Anatomical segmentation | Pelvic registration | fetal head registration |
|---|---|---|---|
| Architecture | 3D Attention U-Net (MONAI) | VxmPairwise (VoxelMorph) | VoxelMorph (MONAI) |
| Input | T2w MRI, single channel | Moving and fixed pelvic masks, each 9-channel one-hot | Moving and fixed masked, pose-normalised T2w images |
| Input size (voxels) | 256<sup>3</sup> | 128<sup>3</sup> | 128<sup>3</sup> |
| Output | 16 classes (background + 15 labels) | Diffeomorphic deformation + warped moving labels | Diffeomorphic deformation + warped moving image |
| Feature widths | 16, 32, 64, 128, 256 | 16, 32, 32, 32, 32, 16, 16 | 16, 32, 32, 32, 32, 32; 16, 16 |
| Integration steps | – | 7 | 7 |
| Subjects (train/val) | 370 / 9 | 119 / 21 | 181 / 31 |
| Loss | Weighted Dice + cross-entropy | Dice + diffusion; fine-tuning: Dice + 0.5× surface distance + diffusion | Local NCC + bending energy |
| Optimiser | AdamW | Adam | Adam |
| Learning rate | 10<sup>−4</sup> | 10<sup>−4</sup>; 2 × 10<sup>−5</sup> (fine-tuning) | 10<sup>−4</sup> |
| Batch size | 1 | 1 | 1 |
| Training duration | 20,000 iterations | 130 + 60 epochs | 200 epochs |
| Model selection | Highest validation Dice | Lowest validation loss | Lowest validation loss |

#### 3.4.1. Anatomical segmentation and ROI extraction

##### Network and training

A 3D Attention U-Net implemented in MONAI was trained to segment the nine pelvic and six fetal head labels (Section 3.2) jointly from a single-channel T2-weighted image, with 16 output channels including background. The network has five resolution levels with four twofold downsampling steps, 3 × 3 × 3 convolutional kernels and a dropout rate of 0.2. The annotated data were split at the subject level into training (*n* = 370) and validation (*n* = 9) sets, with the 40 test cases excluded. As annotations became available in batches, the network was trained incrementally, with each round initialised from the best weights of the previous one. Intensities were scaled to [0, 1]. Augmentation consisted of random 3D rotations of up to 0.2 rad about each axis, reflecting variation in maternal and fetal pose, and left–right flips with the paired left and right labels swapped accordingly. Images were interpolated bilinearly and labels by nearest neighbour. The loss combined Dice and cross-entropy terms, with higher weights for small or difficult structures such as the coccyx, and was minimised with AdamW (learning rate 10^−4^, weight decay 10^−5^, batch size 1) for 20,000 iterations. The checkpoint with the highest mean validation Dice was retained. The validation set was augmented in the same way, so that checkpoint selection favoured robustness to pose; it was used only for this selection and was therefore kept small, with performance assessed on the independent test set.

##### Inference

The input reconstruction is resampled to 1.5-mm isotropic resolution, centre-cropped or padded to 256^3^ voxels and scaled to [0, 1]. The trained network is then applied, and the 15-label segmentation is obtained as the voxel-wise argmax of its output. The transformation to the original image coordinates is stored, so that every later output can be mapped back to the input space. To remove small spurious components without discarding anatomy that is split into several parts, each anatomy retains its largest connected component and any component of at least 30% of its volume. The pelvic and fetal head masks are then dilated and used to define anatomy-specific bounding boxes. Each ROI is cropped, scaled isotropically to fit the 128^3^ input grid of the registration networks and centre-padded. Isotropic scaling preserves aspect ratio, so differences in shape are left for the registration to resolve. The scaling is inverted when landmarks are mapped back, so all measurements are made at the original physical scale.

#### 3.4.2. fetal head pose normalisation

Acquisition is planned on the maternal anatomy, so the pelvis appears in a consistent orientation across subjects, whereas the fetal head can take any orientation. Learning-based deformable registration accommodates only moderate initial misalignment, and the fetal head branch relies on image intensities, so large head rotations were removed before registration by rigidly aligning each head to a pre-oriented reference template (Fig. 3).

**Fig. 3.**
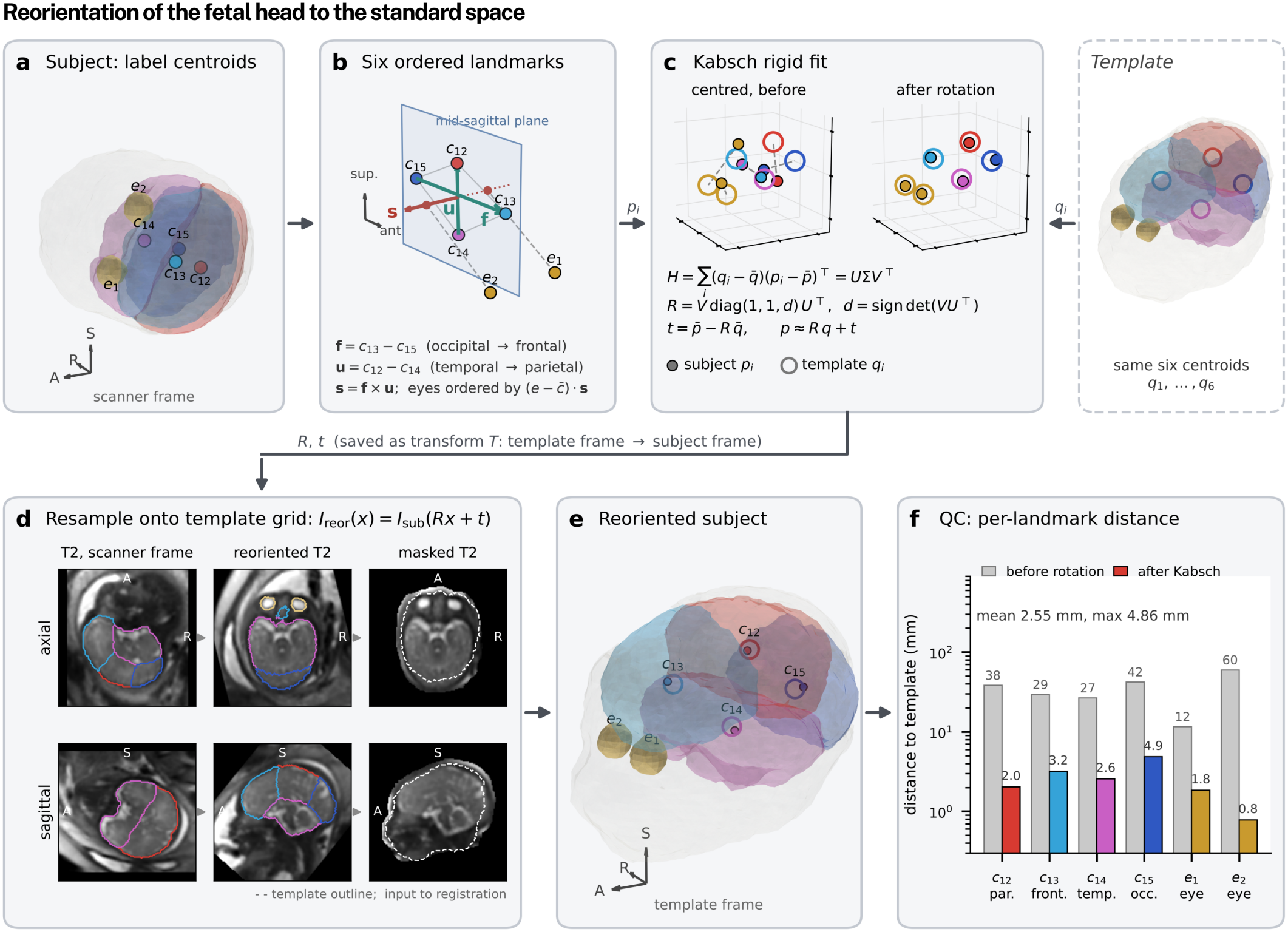
fetal head pose normalisation. Centroids of the four intracranial reference regions and the two eyes are extracted from the segmentation and aligned to the corresponding template centroids using the Kabsch algorithm to estimate a rigid transformation.

The alignment uses six anatomical points derived from the segmentation (Fig. 3b): the centroids **c**_12_–**c**_15_ of the largest connected component of each intracranial reference region, and the centroids **e**_1_ and **e**_2_ of the two eyes. The intracranial centroids lie approximately in the mid-sagittal plane, so on their own they leave the left–right orientation poorly constrained; the eyes lie on either side of this plane and resolve it. To make the eye correspondence independent of how the head lies in the scanner, the eyes are ordered by their projection onto the head’s own lateral axis, **s** = **f** × **u**, where **f** = **c**_13_ − **c**_15_ (occipital to frontal) and **u** = **c**_12_ − **c**_14_ (temporal to parietal).

Given the subject points **p**_*i*_ and the corresponding template points **q**_*i*_ (*i* = 1, …, 6), the rigid transformation from template to subject coordinates, with rotation **R** and translation **t**, is

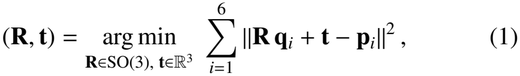

where SO (3) is the set of 3D rotation matrices. It is solved in closed form with the Kabsch algorithm (Arun et al., 1987) (Fig. 3c). With 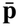 and 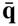 the centroids of the two point sets,

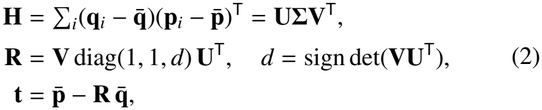

where *d* excludes reflections. The T2-weighted image and labels are resampled onto the template grid as *I*_reor_(**x**) = *I*_sub_(**Rx** + **t**), with linear and nearest-neighbour interpolation, respectively (Fig. 3d). No scaling or deformation is applied, so head size and shape are preserved for registration and biometry. The transformation is stored, and landmarks localised in template space are mapped back to subject coordinates with the same transformation, **Rx** + **t**.

#### 3.4.3. Multi-atlas pelvic landmark localisation

##### Network and training

Pelvic correspondence is estimated with a VoxelMorph network (VxmPairwise) that registers segmentations rather than intensities. At 0.55 T, the pelvic bones show limited and variable contrast with surrounding soft tissue on T2-weighted images, whereas the segmentation provides explicit bone boundaries and separates the individual bones. The moving and fixed pelvises are each represented as nine-channel one-hot 128^3^ volumes. The network predicts a stationary velocity field, which is integrated in seven scaling-and-squaring steps to give a diffeomorphic deformation. Subjects were split 85:15 into training (*n* = 119) and validation (*n* = 21) sets. Moving and fixed subjects were paired at random rather than registered to a single template, so that the network does not specialise to one source anatomy; this matches inference, where each of five atlases acts as the moving image. A baseline model was trained for 130 epochs with Adam (learning rate 10^−4^, batch size 1) using a multi-label Dice loss and a diffusion regulariser on the spatial gradients of the displacement field. Dice is dominated by volume overlap and is relatively insensitive to small boundary offsets, whereas the pelvic landmarks lie on bone surfaces. The baseline was therefore fine-tuned for 60 epochs (learning rate 2 × 10^−5^) with an additional symmetric surface-distance loss computed from physical distance maps truncated at 10 mm. This term was weighted more heavily for the bilateral ischial labels, which carry the ischial spines and tuberosities. The Dice, surface-distance and diffusion terms were weighted 1, 0.5 and 1, and the model with the lowest validation loss was retained.

##### Landmark propagation

Landmarks are propagated from *K* = 5 pelvic atlases. Each atlas *k* provides one-hot bone labels *m*_*k*_ and 32 reference landmarks, represented by their spherical labels *s*_*k,l*_ so that they can be warped like the bone labels. With the target bone labels *f* as the fixed image, the network *g*_*θ*_ predicts a deformation *ϕ*_*k*_ = *g*_*θ*_(*m*_*k*_, *f*) for each atlas independently. Each sphere is warped with trilinear interpolation and located by its intensity-weighted centroid,

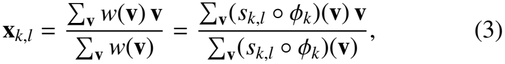

where *w*(**v**) ∈ [0, 1] is the warped value at voxel **v**, giving a sub-voxel position that is converted to world coordinates. Each landmark thus receives five independent estimates, reducing dependence on any single atlas or registration.

##### Anatomy-constrained refinement

*Surface constraints* correct residual boundary misalignment: the 25 landmarks that lie on bone are moved to the nearest point of one bone surface, the midpoint between the nearest points on two surfaces, or the mean of the nearest points on three surfaces of the target segmentation. The constrained estimates are fused by the coordinate-wise median,

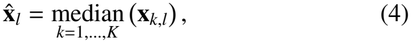

which tolerates poor registration of up to two atlases, and the constraint is reapplied to the fused position. *Sacrococcygeal refinement* then regularises the seven landmarks along the sacrum and coccyx, where coccyx is the least reliably segmented label: the sacrococcygeal junction is centred on the sacral midline, estimated from slice-wise centres of the sacral segmentation; intermediate landmarks are placed at fixed fractions between their neighbours and re-constrained; and lateral deviations of the chain from a fitted 3D line are removed. The final landmarks are rasterised onto the original reconstruction grid.

#### 3.4.4. Multi-atlas fetal head landmark localisation

##### Network and training

Unlike the pelvic bones, the fetal head is well depicted on T2-weighted images, and its coarse reference labels carry little of the internal anatomy that defines landmark positions. fetal head registration is therefore driven by image intensity. A MONAI VoxelMorph network takes the masked, pose-normalised moving and fixed images, concatenated as two channels, and predicts a diffeomorphic deformation with seven integration steps. Non-atlas subjects were split 85:15 and the atlases were added to the training set, giving *n* = 181 training and *n* = 31 validation subjects. Each image was normalised between its 1st and 99th intensity percentiles and scaled to [0, 1] to reduce intensity differences between reconstructions. As for the pelvis, moving and fixed subjects were paired at random, with 100 pairs sampled per epoch and 50 fixed pairs used for validation. The loss combined local normalised cross-correlation (NCC) with a 9^3^ window, which is insensitive to smooth intensity variation, and bending-energy regularisation of the deformation. It was minimised for 200 epochs with Adam (learning rate 10^−4^, batch size 1), and the checkpoint with the lowest validation loss was retained.

##### Landmark propagation

Propagation follows the pelvic branch but operates in the pose-normalised space. Five fetal head atlases, each with a masked, pose-normalised T2-weighted image *m*_*k*_ and 10 reference landmarks, are registered independently to the pose-normalised target image *f*, giving deformations *ϕ*_*k*_ = *g*_*θ*_(*m*_*k*_, *f*). The warped landmark spheres are located by their intensity-weighted centroids (Eq. 3), converted to world coordinates and fused by the coordinate-wise median (Eq. 4). The local NCC of each atlas–target pair is recorded for QC. No surface constraint or geometric refinement is applied to the fetal head landmarks. The fused landmarks are mapped back to the original subject coordinates with the stored rigid transformation (Section 3.4.2) and rasterised onto the original reconstruction grid.

#### 3.4.5. Biometry and relative cephalopelvic positioning

The 45 measurements of the protocol comprise pelvic, fetal head, relative position, presenting cross-section and composite measurements; their full definitions are given in Supplementary Table S1. All are computed in original scanner world coordinates (mm) from the final landmarks and the original-space segmentation.

##### Pelvic planes

Clinically, fetal station and rotation are judged relative to the pelvic planes, so both are defined relative to planes fitted to the landmarks. The inlet plane, *π*_in_, is defined by the inlet transverse endpoints, superior pubic symphysis and sacral promontory, and the midpelvic plane, *π*_mid_, by the inferior pubic symphysis, ischial spines and midpelvic sacral landmark. Each plane is fitted by singular-value decomposition, with centroid **c** and unit normal **n** oriented towards the coccyx tip. The signed distance of a point **x** from a plane is

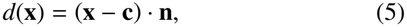

with positive values indicating positions below the plane, towards the outlet.

##### Pelvic and fetal head biometry

Diameters and angles are computed directly from landmark coordinates. Curved lengths and circumferences are computed as arc lengths of cubic splines through ordered landmarks, and the inlet area as the area enclosed by the inlet spline projected onto *π*_in_. HC is estimated from OFD and BPD with Ramanujan’s ellipse approximation,

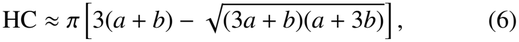

where *a* = OFD*/*2 and *b* = BPD*/*2.

##### Fetal head station and rotation

The leading point of the fetal head is its most descended voxel relative to the inlet plane,

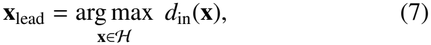

where ℋ is the set of fetal head voxel centres. Its signed distances from *π*_in_ and *π*_mid_ define inlet and midpelvic progression; inlet progression is also normalised by the straight sacrococcygeal length to account for pelvic size. The position of **x**_lead_ relative to the inferior pubic symphysis defines the pubic distance (Youssef et al., 2013) and a 3D analogue of the angle of progression (Barbera et al., 2009). Occiput rotation is measured in *π*_in_ as the signed angle between the projected pelvic anteroposterior axis **a** (promontory to symphysis) and the fronto-occipital axis **o**,

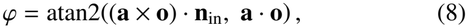

with 0° corresponding to occiput anterior (OA) and positive angles towards the maternal right. It is classified into eight 45° sectors, from OA through the right, posterior and left positions back to left occiput anterior.

##### Presenting cross-section

To compare the part of the head entering the pelvis with the space available, fetal head voxels within ±3 mm of *π*_in_ are projected onto the plane, and their convex hull gives the presenting area and the maximum, anteroposterior and transverse presenting diameters. These are related to the pelvic inlet by the inlet–head area difference and head/inlet area ratio, and to the fetal head by the ratio of the presenting maximum diameter to BPD. When the fetal head does not intersect *π*_in_, these measurements are undefined and excluded from analysis.

##### Composite indices

Published indices relating fetal head size to pelvic capacity are computed from the obstetric conjugate (OC), inlet anteroposterior diameter (AP_in_) and interspinous diameter (ISD): the Magnin index, OC + inlet transverse diameter (Magnin et al., 1975); the HC/OC ratio (Pasquo et al., 2022); the cephalopelvic disproportion (CPD) index, min(AP_in_, ISD) − BPD (Abitbol et al., 1991); and the cephalopelvic index difference (CID), (OC + ISD)*/*2 − BPD (Li et al., 2023). HC is also related to the inlet (IC) and midpelvic (MC) circumferences by the HC/IC and HC/MC ratios. As fetal abdominal circumference is not available, the fetal–pelvic index (Morgan et al., 1986) is replaced by a modified version,

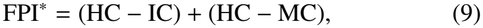

which is therefore not directly comparable with published FPI thresholds.

### 3.5. Quality control and normative reference

Each pipeline stage is paired with an automated quality control (QC) step that flags its outputs for inspection without modifying them. Each check returns *Good* (no rule triggered), *Acceptable* (a soft threshold crossed; inspection advised) or *QC concern* (a hard threshold crossed, or an output missing or not computable), and a stage takes the worst verdict of its checks. *Fixed rules* detect structural failures with predefined thresholds, such as missing labels or folding of the deformation field (non-positive Jacobian determinant). *Cohort rules* compare quality metrics with their distribution over the full cohort (419 scans, including the test cases), rating values beyond the 5th/95th percentile, in the direction of poorer quality, as Acceptable and beyond the 2.5th/97.5th percentile as QC concern (Table 2). For landmark propagation, these include the atlas spread of each landmark, the root-mean-square distance of the five atlas predictions from their mean.

**Table 2.** Automated quality-control checks applied at each pipeline stage. Fixed rules use predefined thresholds; cohort rules use percentiles of the full cohort. NCC = normalised cross-correlation; ROI = region of interest; T2w = T2-weighted.

| Stage | Fixed rules | Cohort rules |
|---|---|---|
| Segmentation | Label presence; connected-component fragmentation | Label volume |
| ROI extraction | Label presence; valid bounding box; border contact; voxels removed by component cleanup | – |
| fetal head pose normalisation | Landmark and label presence; border contact; residual rotation | Landmark fit error; left–right symmetry of labels and T2w intensity |
| Pelvic landmark propagation | Landmark count; deformation folding | Atlas spread; registration Dice and surface distance |
| fetal head landmark propagation | Landmark count | Atlas spread; local NCC |
| Biometry | – | Normative percentile given the selected predictors |

Final measurements are not assigned failure verdicts, because an atypical value may reflect true anatomy. Instead, each is scored against a normative model fitted on the first scan of each of the 367 subjects, including the test cases: an ordinary least-squares model with one of four predictor sets (none, maternal height, gestational age at MRI, or both), selected by the Akaike information criterion, with normal residuals or, for the presenting cross-section measurements (*n* = 359), empirical centiles. The resulting percentile is reported as within (5th–95th), near (2.5th–5th or 95th–97.5th) or outside the reference range; occiput rotation, a circular quantity, has no normative centile.

### 3.6. Interactive interface for automated analysis and reporting

To make the outputs easier to inspect, the pipeline was wrapped in a web-based research prototype built with Plotly Dash. The user uploads a reconstructed 3D T2-weighted volume with maternal height and gestational age at MRI, the predictors of the normative models. The pipeline then runs in the background, using the same code as the standalone version, while the interface shows the progress, QC verdict and log of each stage. Results are presented in four views: maternal pelvimetry, fetal head biometry, relative cephalopelvic assessment and quality control. Each analysis view combines (i) an orthogonal slice viewer with the segmentation and landmarks overlaid on the T2-weighted image, (ii) a linked interactive 3D view of the anatomy, landmarks and measurement geometry (planes, diameters and contours), (iii) a table listing each measurement with its expected value, z-score, percentile and reference-range category, and (iv) normative charts showing the case against the centile curves. Selecting a measurement in the table displays its geometry in 3D and highlights its chart. The QC view lists the metrics and verdicts of each stage (Section 3.5). It is intended for inspecting results and has not been evaluated for usability or clinical use.

### 3.7. Implementation and computational environment

The framework was implemented in Python 3.14 with PyTorch 2.13 (CUDA 13.0), MONAI 1.6.0, VoxelMorph 0.3.3, NumPy, SciPy, scikit-image and NiBabel; the interface used Plotly 7.1 and Dash 4.5. The segmentation network was trained on NVIDIA RTX A6000 GPU (24 GB), and the registration networks on an NVIDIA L4 GPU (24 GB) in Google Colab with fixed random seeds. At inference, segmentation runs on the CPU, and registration uses a CUDA-capable GPU when available and falls back to the CPU otherwise, so the pipeline does not require a GPU. Runtimes (Section 4.9) were measured on a Windows 11 laptop with an NVIDIA GeForce RTX 5070 Ti Laptop GPU, a 16-thread Intel CPU and 34 GB RAM. Code is available at https://github.com/SVRTK/MiBirth_analysis

### 3.8. Evaluation

The pipeline was evaluated on the 40 held-out test cases against the reference annotations. Segmentation was assessed per label with the Dice similarity coefficient and the symmetric 95th-percentile Hausdorff distance (HD95), and landmark localisation by the 3D Euclidean distance to the reference landmarks. For biometric agreement, all measurements were recomputed from the reference annotations with the same code and compared using the mean absolute error, relative error, intraclass correlation coefficient ICC(A,1) (two-way, absolute agreement, single measurements) and Bland–Altman 95% limits of agreement; occiput rotation was compared by circular difference, and presenting cross-section measurements only where defined in both. To relate the two, the error of each millimetre measurement was compared with the mean error of its defining landmarks.

Two observers (AU,YG) with 8 and 2 years of experience in fetal MRI analysis also rated every landmark placement by consensus as good (4), correctly placed; acceptable (3), minor deviation not expected to affect the measurements; fair (2), deviation for which correction would be advisable; or poor (1), incorrect or failed placement.

An ablation study assessed three design choices: (i) multi-atlas fusion and refinement, comparing a single atlas, mean and median fusion and the full pipeline; (ii) surface-aware fine-tuning, comparing the baseline and fine-tuned pelvic networks; and (iii) random-pair training, comparing a pelvic network trained with a fixed template source and the random-pair network by registration Dice on 10 validation subjects warped from the template and from a random training subject. Paired comparisons used two-sided Wilcoxon signed-rank tests on per-subject mean errors.

Finally, the QC was evaluated against the measured errors: atlas spread was correlated with landmark error (Spearman), errors were compared between cases rated Good and flagged cases, using each case’s worst verdict across all stages except biometry (Mann–Whitney U), and landmark errors were compared across visual ratings (Kruskal–Wallis). A significance level of 0.05 was used throughout.

## 4. Results

We first present the resulting biometry protocol (Section 4.1), followed by the evaluation of the pipeline on the 40 held-out test cases (Sections 4.2–4.9).

### 4.1. Proposed cephalopelvic biometry protocol

The final protocol extends our earlier protocol (Uus et al., 2025b) from 12 to 45 measurements (Fig. 4). They are defined by 24 of the 32 pelvic landmarks and 8 of the 10 fetal head landmarks (Fig. 1); the remaining landmarks are retained for future extensions. The 19 pelvic measurements include the classical obstetric diameters of the inlet, midpelvis and outlet, together with measurements that cannot be obtained reliably from individual 2D slices, such as the iliopectineal lengths, the straight and curved sacrococcygeal lengths, the inlet and midpelvic circumferences and the inlet area. The six fetal head measurements comprise the standard biometric diameters and HC (Salomon et al., 2019), together with the mentovertical and suboccipitobregmatic diameters, which correspond to the presenting diameters of the head in different degrees of flexion.

**Fig. 4.**
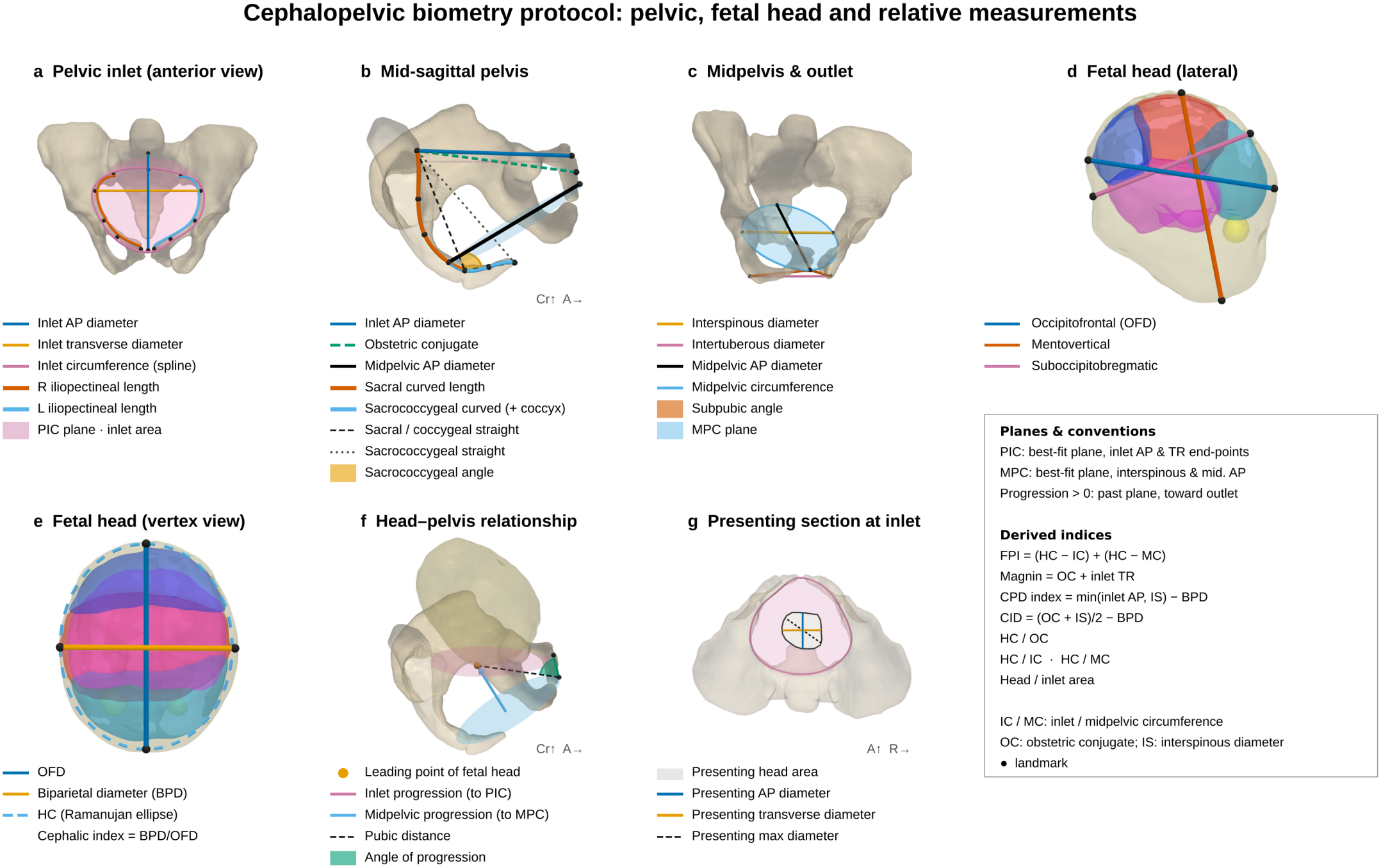
Proposed 3D cephalopelvic biometry protocol: the pelvic, fetal head and relative cephalopelvic measurements, shown on the segmented anatomy and landmarks.

The 15 relative cephalopelvic measurements are the main extension of the protocol. Fetal head station is described by inlet and midpelvic progression, pubic distance and angle of progression, and rotation by the occiput rotation angle and the derived occiput position. The presenting part of the head at the inlet is characterised by its diameters and area and related to the inlet and to fetal head size. Finally, five published indices (FPI^∗^, Magnin index, HC/OC ratio, CPD index and CID) allow comparison with established approaches to the assessment of cephalopelvic disproportion.

### 4.2. Segmentation accuracy

Segmentation results are reported as median (IQR) over the 40 test cases (Table 3). The large pelvic bones were segmented most accurately, with Dice scores of 0.91–0.93 for the ilia and sacrum and an HD95 of 2.12 mm for the ilia, ischia and pubic bones. The smallest bony structures were the most difficult: the coccyx had the lowest Dice (0.78) and was consistently under-segmented (median volume difference −14.7%), followed by the pubic bones (0.84–0.85), while the largest HD95 values were for the S1 vertebra (4.50 mm) and the coccyx (3.96 mm). The fetal head surface reached a Dice of 0.89 (HD95 3.35 mm), and the head reference regions a pooled Dice of 0.90.

**Table 3.** Segmentation accuracy on the 40 test cases, median (IQR). The five fetal head reference regions (eyes, parietal, frontal, temporal lobe and cerebellum, occipital) are pooled (40 cases × 5 regions). HD95 values are quantised by the 1.5-mm voxel size.

| Structure | Dice | HD95 (mm) |
|---|---|---|
| *Maternal pelvis* |  |  |
| Sacrum | 0.91 (0.89–0.92) | 3.18 (3.00–3.43) |
| S1 vertebra | 0.87 (0.84–0.90) | 4.50 (3.35–5.56) |
| Coccyx | 0.78 (0.74–0.81) | 3.96 (3.00–5.46) |
| Ilium (right) | 0.93 (0.92–0.94) | 2.12 (1.50–2.12) |
| Ilium (left) | 0.92 (0.92–0.93) | 2.12 (2.12–2.12) |
| Ischium (right) | 0.90 (0.88–0.92) | 2.12 (1.50–2.12) |
| Ischium (left) | 0.90 (0.88–0.90) | 2.12 (2.12–2.60) |
| Pubis (right) | 0.85 (0.82–0.87) | 2.12 (1.50–2.60) |
| Pubis (left) | 0.84 (0.81–0.86) | 2.12 (2.12–3.00) |
| *Fetal head* |  |  |
| Head surface | 0.89 (0.88–0.91) | 3.35 (2.60–3.35) |
| Head reference regions (pooled) | 0.90 (0.85–0.93) | 3.00 (2.12–4.24) |

Most labels were segmented as a single connected component. Extra fragments occurred in 0–27.5% of cases per label and were always smaller than 30% of the main component, so they were removed before ROI extraction. The fetal head surface was fragmented in all 40 cases (mean 12 components), again only by small fragments, reflecting its thin-shell geometry.

### 4.3. Landmark localisation

Fig. 5 shows the localisation error and visual rating of the 32 landmarks used for biometry. The mean (± SD) error over all pelvic landmarks was 5.6 ± 3.0 mm, with per-landmark medians ranging from 3.0 mm (upper sacral point) to 8.7 mm (right iliopubic eminence). fetal head landmarks had a mean error of 5.2 ± 2.1 mm and a narrower range of medians, from 3.7 mm (vertex) to 5.7 mm (suboccipital landmark).

**Fig. 5.**
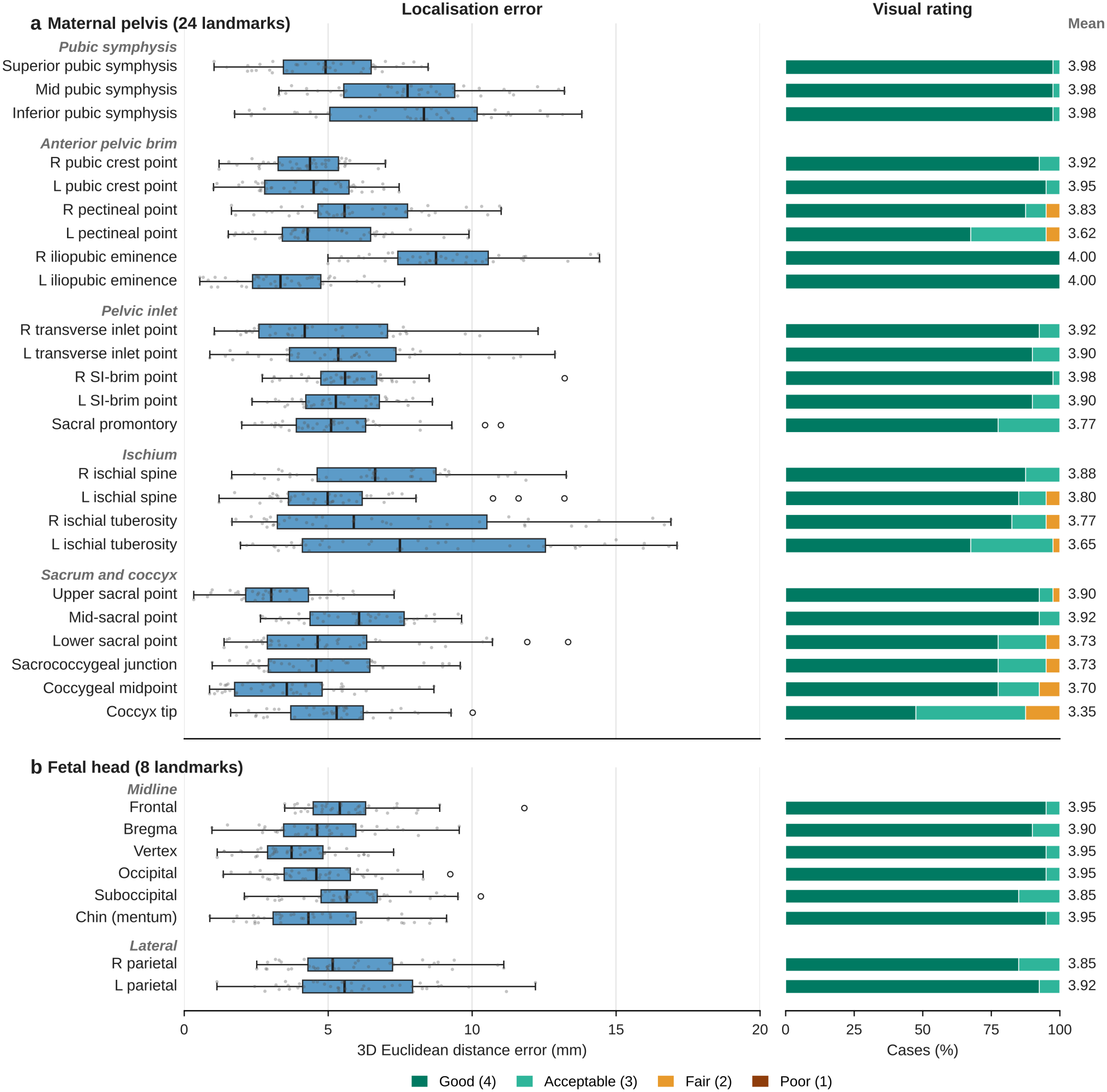
Landmark localisation error and visual rating for the (a) 24 maternal pelvic and (b) 8 fetal head landmarks used for biometry on the 40 test cases. Left: 3D Euclidean distance to the reference landmark; boxes show the median and IQR, whiskers the range within 1.5×IQR, and points individual cases. Right: distribution of visual ratings by consensus of two observers, with the mean score per landmark. SI = sacroiliac.

The largest pelvic errors were at the inferior pubic outlet, namely the ischial tuberosities (medians 7.5 and 5.9 mm, IQR up to 8.4 mm) and the inferior and mid pubic symphysis (8.3 and 7.8 mm), and at the right iliopubic eminence (8.7 mm, more than twice its left counterpart). For several of these landmarks the error was a constant offset rather than random scatter: in scanner coordinates, the right iliopubic eminence was placed about 5.1 mm to the right of and 6.1 mm posterior to the reference in every case, and the inferior and mid pubic symphysis about 7 mm anterior in almost all cases.

Of the 1280 visually rated landmark placements, 98.3% were rated acceptable or good and none poor. All 22 fair ratings were in the pelvis, most often for the coccyx tip (5 cases) and the coccygeal midpoint (3 cases), and all fetal head landmarks were rated acceptable or good (mean score 3.85–3.95). The landmarks with the largest constant offsets were nevertheless rated good in almost every case (right iliopubic eminence in all 40, inferior and mid pubic symphysis in 39), suggesting a difference in landmark definition between the atlas and reference annotations rather than implausible placement.

### 4.4. Biometric agreement

Agreement between automated and reference biometry is summarised for key measurements in Table 4, and for all measurements in Supplementary Table S2. Of the 44 numerical measurements, 24 reached an ICC of at least 0.90, 13 an ICC between 0.75 and 0.90, and 7 an ICC below 0.75.

**Table 4.** Agreement between automated and reference biometry for key measurements on the 40 test cases. Bias = mean of (automated − reference); LoA = Bland–Altman 95% limits of agreement; MAE = mean absolute error; Rel. error = median absolute error relative to the reference value; ICC = intraclass correlation (absolute agreement, single measurement). Relative errors are not reported for signed quantities. Occiput rotation is circular: its errors were computed as angular differences wrapped to [−180°, 180°), and its reference mean and ICC are not reported. All measurements: Supplementary Table S2.

| Measurement | Unit | Reference (mean ± SD) | Bias [95% LoA] | MAE | Rel. error (%) | ICC |
|---|---|---|---|---|---|---|
| *Maternal pelvis* |  |  |  |  |  |  |
| Inlet AP diameter | mm | 135.0 ± 8.3 | −1.6 [−7.0, 3.8] | 2.7 | 1.8 | 0.92 |
| Inlet transverse diameter | mm | 140.0 ± 8.1 | −1.4 [−4.8, 2.0] | 1.8 | 1.0 | 0.96 |
| Obstetric conjugate | mm | 136.5 ± 8.2 | 0.3 [−6.3, 6.8] | 2.6 | 1.7 | 0.91 |
| Inlet circumference | mm | 443.3 ± 18.6 | −3.6 [−10.5, 3.3] | 4.0 | 0.8 | 0.96 |
| Inlet area | mm<sup>2</sup> | 14367 ± 1242 | 159 [−321, 639] | 237 | 1.6 | 0.97 |
| Midpelvic AP diameter | mm | 126.4 ± 8.3 | 4.8 [0.0, 9.6] | 4.9 | 3.8 | 0.82 |
| Interspinous diameter | mm | 123.5 ± 6.6 | −1.7 [−7.5, 4.2] | 2.7 | 1.6 | 0.87 |
| Intertuberous diameter | mm | 119.2 ± 7.3 | −7.6 [−21.0, 5.9] | 8.2 | 4.8 | 0.32 |
| Sacrococcygeal angle | deg | 119.6 ± 9.6 | −8.5 [−18.0, 0.9] | 8.6 | 7.4 | 0.63 |
| Subpubic angle | deg | 97.2 ± 5.0 | −8.1 [−16.0, −0.3] | 8.2 | 9.4 | 0.26 |
| *Fetal head* |  |  |  |  |  |  |
| OFD | mm | 110.9 ± 4.9 | 1.0 [−2.3, 4.4] | 1.5 | 1.2 | 0.91 |
| BPD | mm | 93.0 ± 3.6 | 1.3 [−0.9, 3.6] | 1.4 | 1.5 | 0.89 |
| HC | mm | 321.1 ± 12.3 | 3.7 [−3.5, 10.9] | 4.4 | 1.3 | 0.90 |
| Mentovertical diameter | mm | 128.8 ± 5.5 | −0.8 [−5.7, 4.0] | 1.9 | 1.1 | 0.86 |
| Suboccipitobregmatic diameter | mm | 99.1 ± 4.3 | 2.9 [0.0, 5.7] | 2.9 | 2.9 | 0.75 |
| *Fetal head relative to the pelvis* |  |  |  |  |  |  |
| Inlet progression | mm | 29.8 ± 14.4 | 1.3 [−2.4, 5.1] | 1.9 | – | 0.99 |
| Midpelvic progression | mm | −28.6 ± 12.2 | 2.5 [−4.3, 9.4] | 3.5 | – | 0.94 |
| Angle of progression | deg | 82.9 ± 10.6 | 3.3 [−3.3, 9.9] | 4.1 | 4.9 | 0.91 |
| Occiput rotation | deg | – | 2.1 [−2.2, 6.4] | 2.5 | – | – |
| Presenting max diameter | mm | 94.5 ± 15.0 | 0.7 [−5.9, 7.3] | 2.4 | 1.9 | 0.97 |
| Head/inlet area ratio | – | 0.44 ± 0.13 | 0.005 [−0.042, 0.052] | 0.018 | 3.2 | 0.98 |
| *Literature indices* |  |  |  |  |  |  |
| FPI<sup>*</sup> | mm | −203.2 ± 38.4 | 3.9 [−16.5, 24.3] | 9.1 | – | 0.96 |
| Magnin index | mm | 276.5 ± 12.2 | −1.1 [−8.4, 6.1] | 3.2 | 1.1 | 0.95 |

#### Pelvic inlet and fetal head

Inlet measurements and fetal head diameters agreed closely with the reference, with ICCs of 0.89–0.97 and relative errors of about 1–2%. The OFD, BPD and suboccipitobregmatic diameter showed a small positive bias, which was consistent for the suboccipitobregmatic diameter (+2.9 mm; lower limit of agreement 0.0 mm). The literature indices built from these measurements also agreed well (FPI^∗^ and Magnin index, ICC 0.96 and 0.95).

#### Fetal head relative to the pelvis

Measurements of fetal head position showed the highest agreement overall. Inlet progression had an ICC of 0.99 and a mean absolute error of 1.9 mm, all seven presenting cross-section measurements had ICCs between 0.96 and 0.98, and occiput rotation was estimated with a mean absolute error of 2.5°.

#### Mid and lower pelvis

Agreement was moderate for midpelvic measurements (midpelvic AP diameter ICC 0.82, interspinous diameter 0.87) and lowest for the seven measurements of the pelvic outlet and sacrococcygeal region: the intertuberous diameter (ICC 0.32), subpubic angle (0.26), sacrococcygeal angle (0.63), coccygeal straight length (0.55) and the sacral and sacrococcygeal lengths (0.68–0.71). For most of these, the error was largely systematic. The subpubic and sacrococcygeal angles were under-estimated by 8.1° and 8.5°, with the bias accounting for nearly all of the absolute error, and the midpelvic AP diameter was over-estimated by 4.8 mm, consistent with the anterior offset of the inferior pubic symphysis (Section 4.3). The intertuberous diameter combined a negative bias (−7.6 mm) with the widest limits of agreement (−21.0 to +5.9 mm), reflecting the large and variable errors of the ischial tuberosities. The origin of these errors is analysed in Section 4.6.

### 4.5. Ablation study

Landmark errors for the ablation study are summarised in Table 5; paired comparisons use each subject’s mean landmark error (*n* = 40).

**Table 5.** Ablation of the landmark localisation stage: localisation error on the 40 test cases, mean ± SD in mm, pooled over the 24 pelvic and 8 fetal head landmarks used for biometry. Single atlas: the five atlases pooled. No refinement is applied to the fetal head, so its pipeline output is the median fusion. ^†^Final pipeline.

| Configuration | Pelvis | Fetal head |
|---|---|---|
| *(a) Atlas fusion and refinement* |  |  |
| Single atlas | 7.52 ± 4.75 | 6.03 ± 2.65 |
| Mean fusion | 6.27 ± 3.91 | 5.23 ± 2.25 |
| Median fusion | 6.44 ± 4.16 | **5.15 ± 2.07**<sup>†</sup> |
| + anatomy-constrained refinement<sup>†</sup> | **5.63 ± 2.95** | – |
| *(b) Pelvic registration network* |  |  |
| Baseline | 6.17 ± 3.22 | – |
| Surface-aware<sup>†</sup> | **5.63 ± 2.95** | – |

#### Multi-atlas fusion and anatomy-constrained refinement

Fusing the five atlases reduced the localisation error compared with a single atlas. For the pelvis, the full pipeline reduced the mean error from 7.52 to 5.63 mm and outperformed the best single atlas in 37 of 40 subjects (per-subject mean 5.58 vs. 6.75 mm, *p <* 0.001). For the fetal head, median fusion reduced the mean error from 6.03 to 5.15 mm and outperformed the best single atlas in 28 of 40 subjects (4.92 vs. 5.33 mm, *p* = 0.003), and was more accurate than mean fusion (*p* = 0.006). For the pelvis, the raw median was slightly less accurate than the raw mean (6.21 vs. 5.95 mm, *p <* 0.001), but applying the surface constraints and sacrococcygeal refinement after median fusion improved on it in 36 of 40 subjects (5.58 vs. 6.21 mm, *p <* 0.001) and gave the lowest error of all configurations. Refinement mainly removed large errors, reducing the standard deviation of the pelvic landmark error from 4.16 to 2.95 mm.

#### Surface-aware registration

Surface-aware fine-tuning reduced the mean pelvic landmark error from 6.17 to 5.63 mm, with a lower error in all 40 subjects (*p <* 0.001). Bone overlap changed little (mean Dice 0.902 vs. 0.906), but surface agreement improved (mean surface distance 0.61 vs. 0.54 mm), consistent with the landmarks lying on bone surfaces. Neither network produced folding.

#### Random-pair training

A pelvic network trained with the template as the fixed source lost accuracy when another subject was used as the source (mean Dice 0.933 vs. 0.862), with cross-source Dice varying widely (0.65–0.95). Training on random pairs reduced this drop from 0.071 to 0.015 (0.936 vs. 0.921) on the same validation subjects, without folding. The fetal head network, also trained on random pairs, was equally source-independent (mean local NCC 0.210 from the template vs. 0.212 from other subjects).

### 4.6. Propagation of landmark error to biometry

Fig. 6 compares, for the 30 measurements in millimetres, the mean absolute measurement error with the mean 3D error of the landmarks that define each measurement. For 26 of the 30 measurements the measurement error was smaller, and the ratio of measurement error to landmark error had a median of 0.56 (IQR 0.47–0.81). This is expected, because the component of a landmark error perpendicular to the measured direction changes a distance only marginally. The ratio was lowest for the head diameters (BPD 0.24, OFD 0.30) and the inlet transverse diameter (0.33), and close to one for the coccygeal straight length (0.99).

**Fig. 6.**
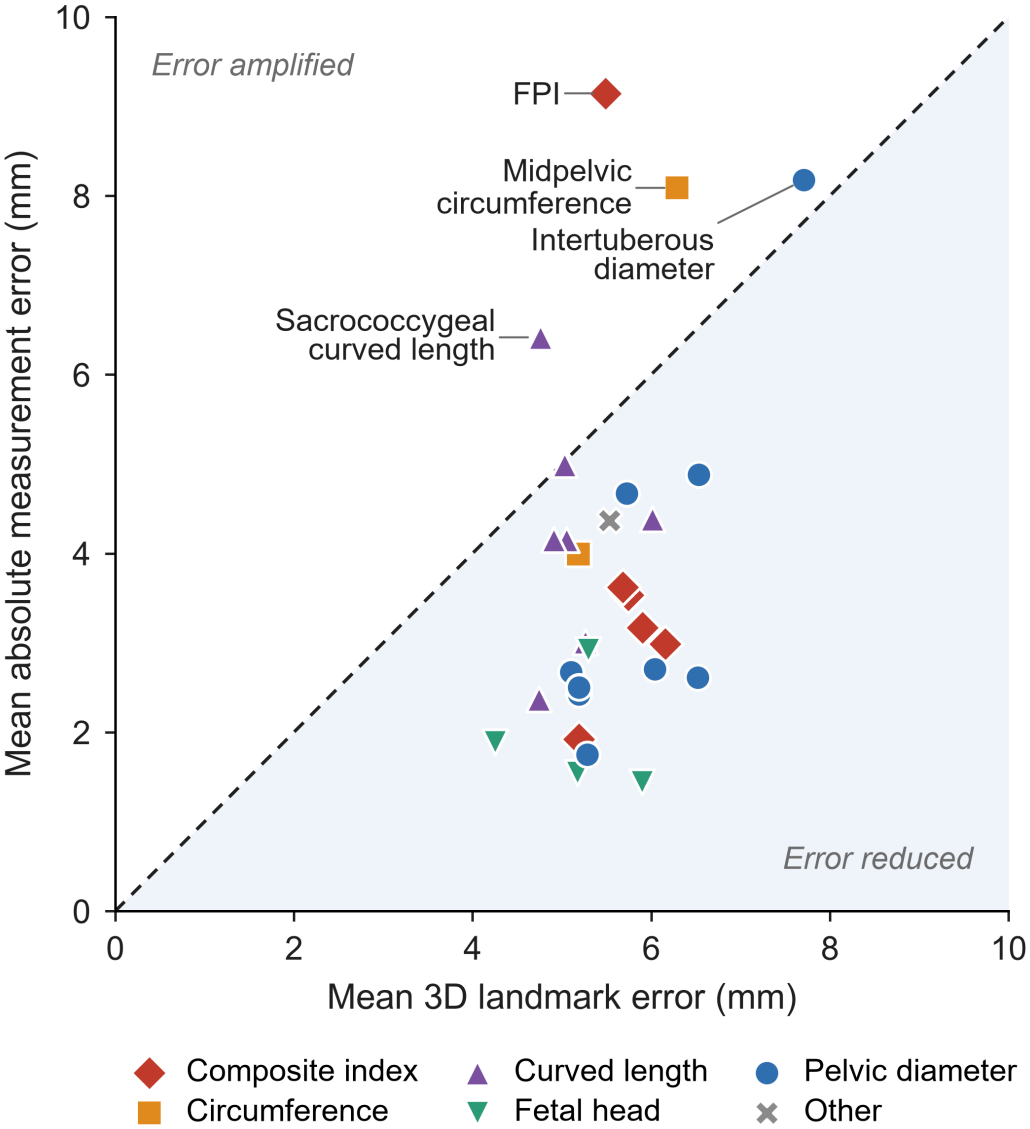
Mean absolute measurement error against the mean 3D error of the landmarks that define each measurement, for the 30 measurements in millimetres (40 test cases). Points below the dashed line have a smaller error than their landmarks; labelled points are the four measurements whose error exceeds their landmark error.

Four measurements had a larger error than their landmarks. Three combine several segments, whose errors add up rather than cancel: the sacrococcygeal curved length (7 landmarks; 6.42 vs. 4.76 mm), the midpelvic circumference (4 landmarks; 8.09 vs. 6.29 mm) and FPI^∗^ (19 landmarks; 9.14 vs. 5.49 mm). FPI^∗^ nevertheless kept a high ICC (0.96) because of its large between-subject range. The fourth, the intertuberous diameter (8.18 vs. 7.71 mm), is defined by the ischial tuberosities, the least precisely located pelvic landmarks, which lie on broad, flat bone surfaces.

### 4.7. Quality control

#### Atlas spread

The spread of the five atlas predictions did not correlate with landmark error, either for the pelvis (Spearman *ρ* = 0.00, *p* = 0.93, *n* = 960 landmark instances) or for the fetal head (*ρ* = −0.05, *p* = 0.36, *n* = 320), so atlas disagreement is not a useful per-landmark error estimate in this pipeline.

#### QC verdicts

Taking the worst verdict across all stages except biometry, 13 of the 40 test cases were rated Good, 15 Acceptable and 12 QC concern. The flagged cases (*n* = 27) did not have larger errors than those rated Good, either in landmark error (median 5.46 vs. 5.45 mm, *p* = 0.77, Mann–Whitney U) or in biometric relative error (2.03 vs. 2.07%, *p* = 0.93). As the flags are based on deviation from the cohort distribution, on this test set, selected for good reconstruction quality, they mostly mark atypical cases rather than inaccurate outputs.

#### Visual ratings

In contrast, the visual ratings were consistent with the measured landmark error (Kruskal–Wallis *p <* 0.001), with median errors of 5.04 mm for landmarks rated good (*n* = 1121), 5.31 mm for acceptable (*n* = 137) and 7.92 mm for fair (*n* = 22).

### 4.8. Normative reference models

Normative models were fitted for 44 measurements on the pipeline measurements of the first scan of each of the 367 subjects (Supplementary Fig. S2). Model selection by AIC kept maternal height as the only predictor for 26 measurements, gestational age (GA) only for 5, both for 6, and no predictor for 7. Height was retained for most pelvic measurements, with *R*^2^ up to 0.44 (inlet circumference and inlet area), and GA for all fetal head measurements except the cephalic index, with low explained variance (*R*^2^ ≤ 0.10). The seven presenting cross-section measurements used empirical centiles (*n* = 359).

All 40 test cases had height and GA within the fitted ranges, so no centile was extrapolated. Of the 1760 scored measurements (44 per subject), 1516 (86.1%) were within the reference range, 121 (6.9%) near a reference limit and 123 (7.0%) outside the P2.5–P97.5 range, compared with the 5% expected by construction. Outside values were more often high than low (89 vs. 34), which may indicate right-skewed residuals for some measurements that a normal model does not capture. No single measurement or measurement group dominated, but at subject level outside values were concentrated: 28 of the 40 test cases had at least one (median 1.5, range 0–13), and 10 subjects accounted for 88 of the 123. Because the test cases were part of the reference cohort, these figures describe the behaviour of the scoring on the test set rather than providing an independent validation of the reference ranges.

### 4.9. Runtime and illustrative cases

The full pipeline, including all QC steps, was run on the 40 test cases on the hardware described in Section 3.7. All 480 steps (40 cases × 12 steps) completed without failure, and the whole test set was processed in 37.6 min, with a median of 55 s per case (range 52–70 s; Table 6). Pelvic landmark propagation accounted for about half of the total, and QC added a median of 5.7 s per case. A complete run from upload in the research interface (Section 3.6) took about 1 min.

**Table 6.** Processing time per case on the 40 test cases (median, range in seconds). QC times are those of the QC step that follows each stage.

| Stage | Stage (s) | QC (s) |
|---|---|---|
| Segmentation | 9.1 (8.8–16.6) | 1.5 (1.4–1.8) |
| ROI extraction | 5.4 (4.9–6.4) | 3.6 (3.3–4.8) |
| Head pose normalisation | 0.6 (0.5–0.6) | 0.6 (0.6–0.7) |
| Pelvic landmarks | 25.9 (25.0–35.2) | <0.1 |
| Head landmarks | 4.4 (4.3–5.4) | <0.1 |
| Biometry | 2.8 (1.8–4.4) | <0.1 |
| Total per case | 54.5 (52.4–69.9) |  |

Fig. 7 shows the pipeline output for three cases with different modes of birth: vaginal birth, assisted vaginal birth and emergency caesarean section. The cases cover a range of maternal anatomy and fetal head position, with inlet circumference from 430 to 466 mm, inlet progression from +7 to +28 mm, angle of progression from 71° to 84°, and head positions from LOT to ROT. Mode of birth is shown for context only; no association with the measurements is implied. Complete outputs were produced in all three cases, which can also be inspected in the research interface (Supplementary Fig. S3).

**Fig. 7.**
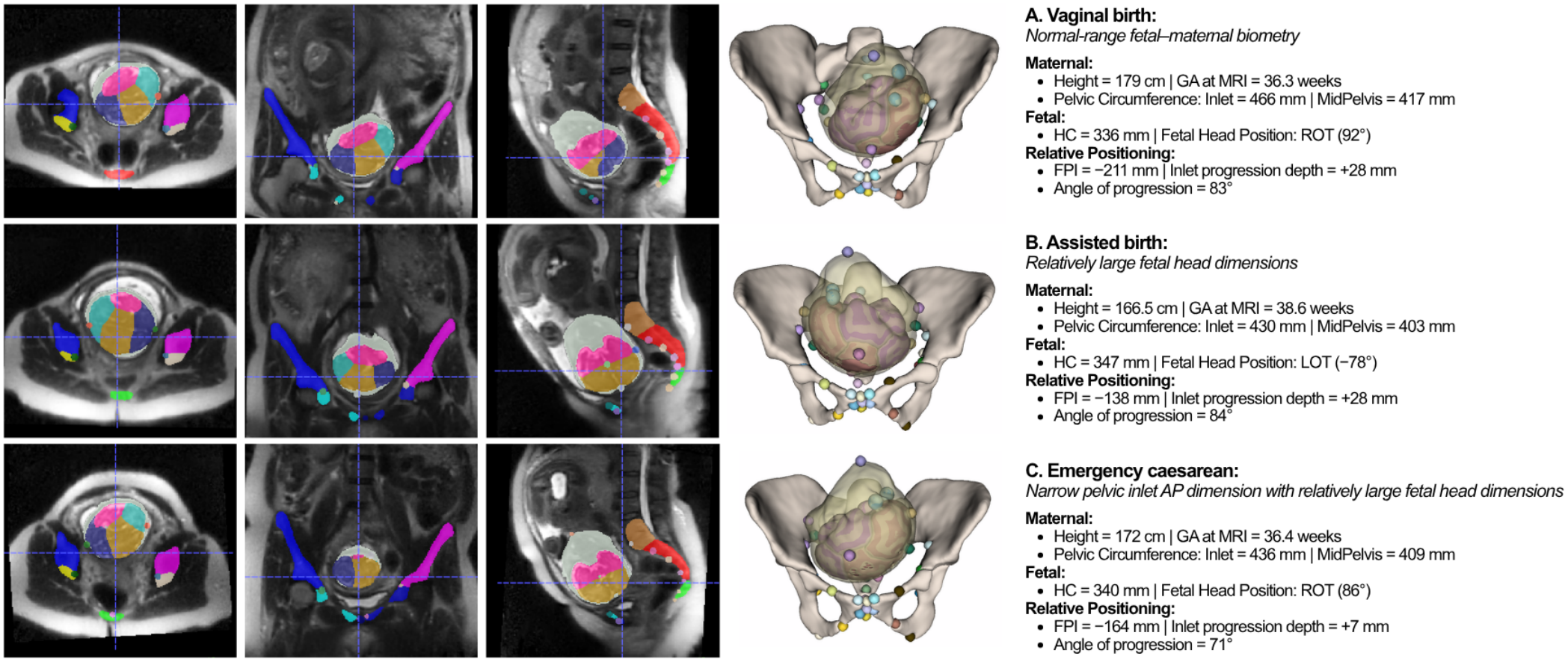
Pipeline output for three cases from the test set with different modes of birth: (a) vaginal birth, (b) assisted vaginal birth and (c) emergency caesarean section. For each case: segmentation of the pelvic bones and fetal head reference regions with landmarks on axial, coronal and sagittal slices; 3D rendering of the segmented pelvis, fetal head and landmarks; and selected maternal, fetal head and relative measurements. FPI^∗^ = modified fetal–pelvic index; GA = gestational age; HC = head circumference; ROT/LOT = right/left occiput transverse.

## 5. Discussion

This work presents a fully automated pipeline that takes a 3D T2-weighted 0.55T fetal MRI volume at term and returns maternal pelvic, fetal head and relative cephalopelvic measurements, together with stage-wise quality control, normative centiles and an interactive research interface. On 40 held-out test cases, the pipeline located pelvic and fetal head landmarks with mean errors of 5.6 and 5.2 mm, no landmark was graded as a failure by expert review, and 37 of the 44 numerical measurements reached an ICC of at least 0.75 against the reference, 24 of them at least 0.90. A complete case was processed in about one minute on a laptop.

This paper extends our earlier work (Uus et al., 2025b), which introduced automated pelvic and fetal head biometry for 0.55T fetal MRI using deep learning-based localisation of 12 pelvic and 6 fetal head landmarks and 12 measurements. To avoid direct localisation of small landmarks, which is difficult at 0.55T, the present pipeline uses multi-label segmentation followed by multi-atlas landmark propagation. This enabled an extended protocol of 24 pelvic and 8 fetal head landmarks, with midpelvic, sacral and coccygeal measurements, presenting cross-section measurements and composite indices, and the pipeline adds fetal head pose normalisation, stage-wise QC, normative scoring and a held-out evaluation with expert grading and ablation. A practical advantage of registration-based propagation is that new landmarks only need to be annotated on a small set of atlases rather than on every training image, so the approach can be extended to further measurements, or transferred to other landmark-based biometry, with little additional annotation.

The ablation study shows why the propagation design works. Fusing five atlases reduces errors that arise from the anatomy of any single atlas, and the coordinate-wise median is robust to an occasional poor registration. For the pelvis, most of the gain came after fusion, from the surface constraints and sacrococcygeal refinement, and from the surface term in registration training. Both exploit the fact that pelvic landmarks lie on bone surfaces, which label-based registration aligns only approximately: a Dice-based objective constrains overlap but leaves landmarks free to slide along a bone boundary. The fetal head did not need such refinement. Its registration is driven by image intensity, so the skull outline and internal anatomy constrain every landmark position, and the head is a single compact structure with limited shape variation at term. Pose normalisation removes the remaining source of difficulty, the large rotations caused by fetal position.

The new relative cephalopelvic measurements, the main extension of the protocol, were also the most reliable: inlet progression reached an ICC of 0.99 and the presenting cross-section measurements 0.96–0.98. The lowest agreement was for classical measurements of the pelvic outlet and sacrococcygeal region, which depend on landmarks on broad surfaces, such as the ischial tuberosities, or on the coccyx, the smallest labelled structure with the lowest segmentation Dice. These measurements are also the least reproducible in manual pelvimetry: in MR pelvimetry, (Keller et al., 2003) reported high intra- and interobserver reliability for the obstetric conjugate, interspinous distance and transverse diameter, but low reliability for the intertuberous distance. In practice, the measurements with high agreement in Table 4 can be used as the primary outputs, whereas the intertuberous diameter, the subpubic angle and the sacrococcygeal measurements should be interpreted with caution.

Direct comparison with other automated methods is limited by differences in modality, landmark definitions and reference standards, but published results provide context. The closest automated MRI pelvimetry method was developed for rectal cancer surgery planning: (Baltus et al., 2025) localised five pelvic landmarks on sagittal 1.5T and 3T MRI with a mean error of 5.6 mm, against a manual inter-observer variation of 3.7 mm. Our pipeline reaches a similar error for 24 landmarks in 3D, in pregnant women at term, at a lower field strength. For the fetal head, automated fetal brain MRI biometry has reported mean absolute differences of 1.2–1.6 mm relative to manual measurements (Avisdris et al., 2021), comparable to inter-observer variability. Our BPD and OFD errors (1.4 and 1.5 mm) are in a similar range, although our methods measure skull rather than brain diameters. Atlas-based landmark propagation on 3D reconstructed fetal MRI has also been used for automated craniofacial biometry (Matthew et al., 2024), supporting registration-based propagation as an established approach for 3D fetal MRI. Earlier 3D models of the maternal pelvis and fetus from MRI, such as those used for childbirth simulation, relied on manual segmentation (Ami et al., 2023). To our knowledge, apart from our earlier conference work, no other method automates joint pelvic and fetal head biometry in fetal MRI.

The use of 0.55T is relevant to this application. Compared with 1.5T and 3T, low-field MRI offers better field homogeneity, fewer susceptibility artefacts, lower specific absorption rate, lower acoustic noise (Ponrartana et al., 2023) and a wider bore, which makes scanning more comfortable in late pregnancy. Low-field fetal MRI has been shown to produce reliable anatomical and functional measurements (Verdera et al., 2023). The main drawback is lower signal-to-noise ratio, which mostly affects small structures with low T2 signal, such as cortical bone. This is reflected in our results, where the coccyx and pubic bones had the lowest segmentation Dice and the coccygeal landmarks most often received a lower expert grade, although the pipeline produced complete outputs for all test cases. Automated analysis has already been integrated into 0.55T scanners for fetal volumetry (Silva et al., 2026); with a runtime of about one minute, the present pipeline could in principle be deployed in the same way, although this was not tested here.

The QC results need careful interpretation. The stage-wise QC compares each case with the cohort distribution, and on this test set it identified anatomically or geometrically atypical cases rather than inaccurate outputs, so it is useful for prioritising review but should not be used as an error detector. Atlas spread did not predict landmark error, most likely because the atlases share systematic errors, such as differences in landmark convention or boundary bias, and therefore agree on the same displaced position: spread captures disagreement between atlases, not their common bias. The expert ratings, in contrast, were consistent with the measured landmark errors, which supports visual review of the landmark overlays as the final check, and the research interface was designed for this purpose. The normative models were fitted on a cohort that included the test cases, so the centiles reported here are descriptive, and the interface has not been evaluated for usability.

These tools address a specific gap. Radiological pelvimetry alone has not been shown to improve outcomes in cephalic presentations, and the Cochrane review concluded that there is insufficient evidence to support X-ray pelvimetry for this purpose (Pattinson et al., 2017). Previous studies of cephalopelvic index using MRI pelvimetry rely on ultrasound-measured fetal biometry, which can be inaccurate in late gestation (Milner and Arezina, 2018). Cephalopelvic disproportion also depends on factors that static measurements do not capture, such as fetal head moulding during labour (Jaufuraully et al., 2022). Larger studies that combine maternal and fetal measurements with other clinical factors are therefore needed, and these studies require measurements that are reproducible and can be obtained at scale. The aim of the MiBirth study is to improve antenatal prediction of mode of birth, including informing risk of cephalopelvic disproportion. This work provides the automated measurements required for these analyses; their predictive value will be assessed in dedicated studies within the MiBirth cohort.

## 6. Limitations and future work

This study has several limitations. First, the reference landmarks were semi-automated annotations corrected by experts, and inter-observer variability was not measured on this dataset, so we cannot state whether the remaining errors lie within the variability of manual annotation. Second, all data came from a single centre and a single 0.55T scanner, and only motion-corrected 3D reconstructions were used; the test cases were selected for good reconstruction quality, so performance on lower-quality reconstructions, at other field strengths and in other populations is unknown. Third, the test set of 40 cases is modest, and the test cases were part of the cohort used to fit the normative models and the QC references. Fourth, part of the landmark error comes from systematic offsets that may reflect annotation convention, which a single reference standard cannot separate from true error. Finally, we did not compare registration-based propagation directly with our earlier segmentation based landmark localisation (Uus et al., 2025b) or other deep learning landmark detection methods trained on the same data.

Future work will address these limitations. An inter-rater study on a subset of cases will establish whether the remaining errors are within manual variability. Optimisation for clinical field strengths (1.5T, 3T) together with validation on data from other centres and on reconstructions of varying quality, is needed before wider use. The QC could be improved with uncertainty estimates that are validated against error, and the pipeline could be integrated with the scanner. Finally, the pipeline makes it possible to measure fetopelvic relationships in large cohorts. In particular, the relative cephalopelvic measurements are candidate inputs for predictive models of labour outcome, which require evaluation in dedicated, adequately powered studies.

## 7. Conclusion

In this work, we introduced a fully automated framework for 3D cephalopelvic biometry from 0.55T fetal MRI that addresses the manual, 2D and separate assessment of maternal and fetal anatomy in conventional pelvimetry. By localising small landmarks through segmentation-guided multi-atlas registration, with surface-aware registration for the pelvis and pose normalisation for the fetal head, the approach provides pelvic, fetal head and relative-position measurements from a single volume. Experiments on 40 held-out cases demonstrated landmark errors of about 5 mm with no failed placements, with consistent improvements over single-atlas propagation and baseline registration. Further analyses showed that the new relative measurements of fetal head station, rotation and presenting cross-section were the most reliable of the protocol.

Beyond these results, our findings suggest that registration-based landmark propagation offers an accurate and annotation-efficient alternative to direct detection for small structures, providing a promising direction for automated biometry in maternal and fetal MRI. Nevertheless, generalisation across centres and scanners remains an important challenge. Future investigations will focus on multi-centre validation and inter-observer comparison to further establish the reliability of the measurements. Overall, this study advances automated fetal MRI analysis by enabling standardised 3D cephalopelvic biometry at the scale required to assess its role in labour outcome.

## Authorship contribution statement

Y.G. and A.U. contributed equally to this work as joint first authors. Y.G. implemented the optimised deep learning measurement pipeline and user interface, contributed to the formalisation of the measurement protocol, and performed pipeline testing, evaluation, and dataset analysis. A.U. implemented the initial measurement pipeline, prepared the training datasets, performed 3D MRI reconstructions, and contributed to the formalisation of the measurement protocol, pipeline evaluation, and dataset analysis. S.B. contributed to data collection, MRI acquisition, formalisation of the measurement protocol, and dataset analysis. H.W. contributed to data collection, MRI acquisition, and dataset analysis. V.K. contributed to data collection and dataset analysis. K.S.C., S.N.S., and J.A.V. contributed to MRI acquisition. D.S., A.D., M.C., J.V.H., L.S., and J.H. provided the datasets and supervised various components of the project. M.R. provided the datasets, contributed to the formalisation of the measurement protocol, and supervised the project. All authors reviewed and approved the final manuscript.

## Data Availability

The MRI data used in this study were acquired as part of the MiBirth study and are not publicly available due to participant privacy and ethical restrictions; they are available from the corresponding author upon reasonable request, subject to institutional ethics approval. The source code is publicly available at https://github.com/SVRTK/MiBirth_analysis.

## Acknowledgments

We thank everyone involved in the acquisition and analysis of the datasets at the Department of Perinatal Imaging and Health at King’s College London and St Thomas’ Hospital. We also thank all participants and their families.

This work was supported by the Medical Research Council (MRC) grant [MR/X010007/1], the NIHR Advanced Fellowship awarded to Lisa Story [NIHR30166X], the UKRI Future Leaders Fellowship (FLF) awarded to Jana Hutter [MR/T018119/1], the Wellcome/EPSRC Centre for Medical Engineering at King’s College London [WT 203148/Z/16/Z], the NIHR Clinical Research Facility (CRF) at Guy’s and St Thomas’, and the National Institute for Health and Care Research (NIHR) Biomedical Research Centre based at Guy’s and St Thomas’ NHS Foundation Trust and King’s College London, and University College London Hospitals (UCLH).

The views expressed are those of the authors and not necessarily those of the NHS, the NIHR, or the Department of Health and Social Care.

## Declaration of generative AI and AI-assisted technologies in the writing process

During the preparation of this work the authors used ChatGPT in order to improve the readability and language of the manuscript. After using this tool, all authors reviewed and edited the content as needed and take full responsibility for the content of the published article.

## Data and code availability

The MRI datasets analyzed in this study were acquired as part of the miBirth study (https://www.mibirthstudy.com/). Due to participant privacy and ethical restrictions, the data are not currently publicly available; however, a public data release is anticipated in the future following study completion and appropriate de-identification. In the interim, the data are available from the corresponding author upon reasonable request and subject to institutional ethics approval.

The source code for the deep learning measurement pipeline and analysis is publicly available on GitHub at https://github.com/SVRTK/MiBirth_analysis.

