## Supplementary Material for "Automated 3D cephalopelvic biometry at term from 0.55T fetal MRI"

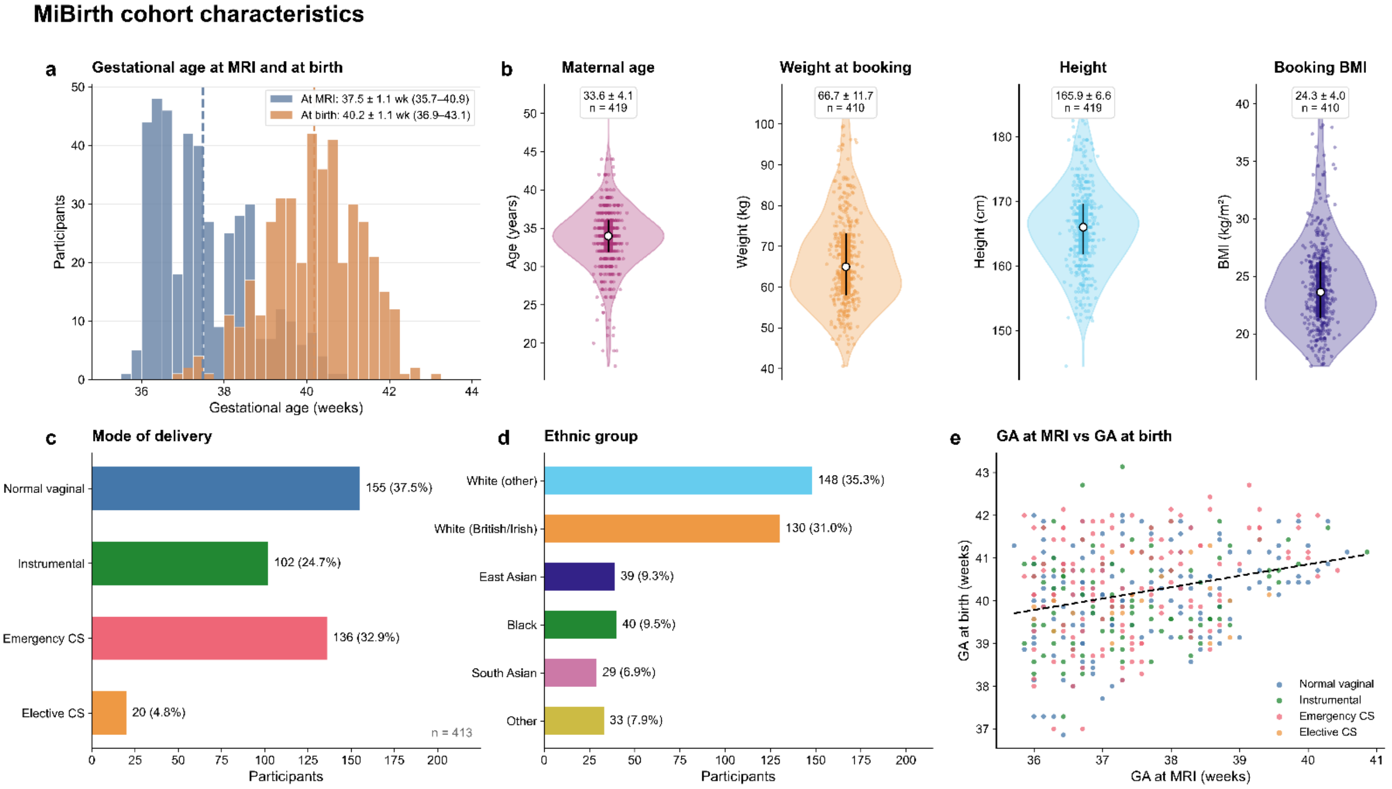


**Supplementary Fig. S1.** Characteristics of the MiBirth cohort used in this study (419 scans). (a) Gestational age at MRI and at birth; dashed lines indicate the means. (b) Maternal age, weight and BMI at booking, and height, shown as violin plots with individual participants; boxes give the mean ± SD and the number of participants with available data, and white markers and bars show the median and interquartile range. (c) Mode of birth. (d) Ethnic group. (e) Gestational age at MRI versus at birth, coloured by mode of birth; the dashed line shows a linear fit. CS = caesarean section; GA = gestational age.

**Supplementary Table S1.** Definitions of the automated cephalopelvic biometry measurements, with the landmarks used, units, supporting sources and an illustration of each measurement on a representative 3D reconstruction. Paired and related measurements share a row (35 rows, 45 measurements).

| No. | Measurement (unit) and definition | Illustration |
|---|---|---|
| ***Maternal pelvis*** | | |
| 1 | **Inlet AP diameter** (mm)<br>Straight distance from the sacral promontory (P20) to the superior pubic symphysis (P14); the anatomical true conjugate. (1) (2) | 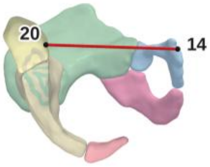 |
| 2 | **Inlet transverse diameter (TR)** (mm)<br>Distance between the right and left transverse inlet points (P18–P19), the widest transverse span of the pelvic brim. (3) (1) | 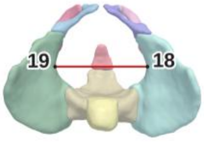 |
| 3 | **Obstetric conjugate (OC)** (mm)<br>Distance from the sacral promontory (P20) to the mid pubic symphysis (P13); the shortest AP diameter the head must pass. (3)(1) (4) | 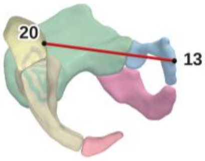 |
| 4 | **Midpelvic AP diameter** (mm)<br>Distance from the inferior pubic symphysis (P12) to the lower sacral point (P17). (1) (2) | 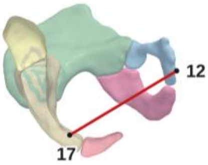 |
| 5 | **Interspinous diameter (ISD)** (mm)<br>Distance between the right and left ischial spines (P15–P16); the narrowest transverse dimension of the midpelvis. (3) (2) | 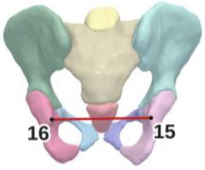 |
| 6 | **Intertuberous diameter (ITD)** (mm)<br>Distance between the right and left ischial tuberosities (P10–P11); the transverse diameter of the pelvic outlet. (3) | 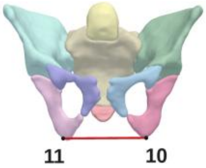 |
| 7 | **Iliopectineal line length, R / L** (mm)<br>Arc length of a smooth spline along each side of the pelvic brim. Right (red): P23–P18–P25–P27–P29. Left (blue): P24–P19–P26–P28–P30. (5) (6) | 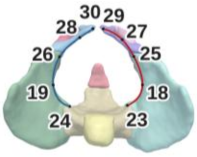 |
| 8 | **Sacral length, straight / curved** (mm)<br>Straight (dashed): P20 to the sacrococcygeal junction (P41). Curved (solid): spline P20–P31–P32–P17–P41 following the anterior sacral surface. (7) (8) | 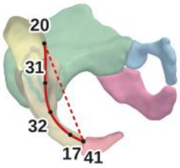 |
| 9 | **Sacrococcygeal length, straight / curved; coccygeal length** (mm)<br>Straight (dashed): P20 to the coccyx tip (P33). Curved (solid): spline P20–P31–P32–P17–P41–P42–P33. Coccygeal (blue): straight P41–P33. (8) | 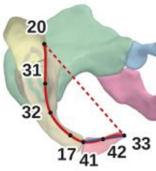 |
| 10 | **Sacrococcygeal angle** (°)<br>Angle at the sacrococcygeal junction (P41) between the sacral promontory (P20) and the coccyx tip (P33). (8) | 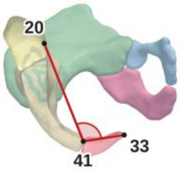 |
| 11 | **Subpubic angle** (°)<br>Angle at the inferior pubic symphysis (P12) between the right (P11) and left (P10) ischial tuberosities. (2) (7) (9) | 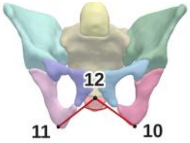 |
| 12 | **Inlet circumference; inlet area** (mm; $mm^2$)<br>Closed spline through the brim landmarks P23–P18–P25–P27–P29–P30–P28–P26–P19–P24–P31. Area: region enclosed by the same contour projected onto the inlet plane (PIC, best-fit plane through P18, P14, P19, P20). (6) (10) (11) | 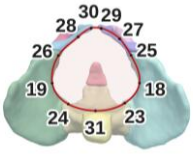 |
| 13 | **Midpelvic circumference** (mm)<br>Closed spline through P12–P15–P17–P16. The midpelvic plane (MPC) is the best-fit plane through the same four landmarks. (10) (11) (12) | 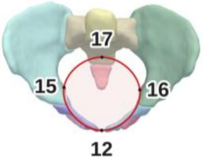 |
| ***Fetal head*** | | |
| 14 | **Occipitofrontal diameter (OFD)** (mm)<br>Distance from the frontal (H16) to the occipital (H17) landmark. (13) | 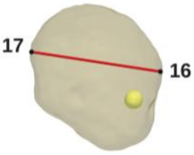 |
| 15 | **Biparietal diameter (BPD)** (mm)<br>Distance between the right (H18) and left (H23) parietal landmarks. (13) | 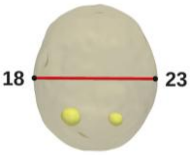 |
| 16 | **Mentovertical diameter (MVD)** (mm)<br>Distance from the chin (H20) to the highest point of the vertex (H19). (1) | 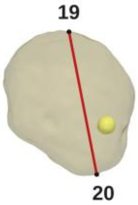 |
| 17 | **Suboccipitobregmatic diameter (SOBD)** (mm)<br>Distance from the suboccipital point (H26) to the bregma (H25). (1) | 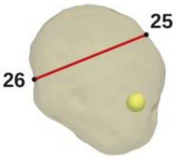 |
| 18 | **Head circumference (HC)** (mm)<br>Ellipse perimeter (Ramanujan approximation) with axes OFD and BPD (blue): $HC = \pi[3(a+b) - \sqrt{(3a+b)(a+3b)}]$, $a = OFD/2$, $b = BPD/2$. (13) (14) | 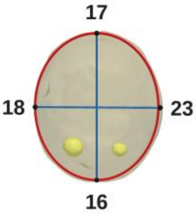 |

| No. | Measurement (unit) and definition | Illustration |
| --- | --- | --- |
| | ***Cephalopelvic relationship*** | |
| 19 | **Inlet / midpelvic progression** (mm)<br>Signed perpendicular distance from the leading point (most descended head point relative to PIC) to the inlet plane (red) and midpelvic plane (blue). Positive = below the plane, towards the outlet. (15) | 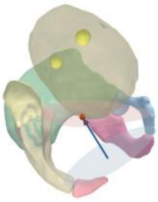 |
| 20 | **Pubic distance** (mm)<br>Distance from the inferior pubic symphysis (P12) to the leading point (orange). (16) [a] | 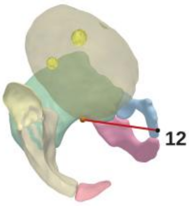  |
| 21 | **Angle of progression (AoP)** (°)<br>Angle at the inferior pubic symphysis (P12) between the superior pubic symphysis (P14) and the leading point (orange). (17) (18) | 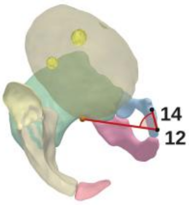  |
| 22 | **Occiput rotation; occiput position** (°)<br>Signed angle in PIC between the pelvic AP axis (P20 to P14, black) and the fronto-occipital axis (H16 to H17, red). 0° = OA; positive towards ROA/ROT/ROP. Classified in 45° sectors: OA, ROA, ROT, ROP, OP, LOP, LOT, LOA. (15) | 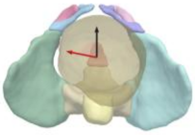 |
| 23 | **Presenting diameters: max / AP / TR** (mm)<br>Head cross-section at PIC (head voxels within ±3 mm, convex hull). Max (dashed): largest chord. AP (red) and TR (blue): chords through the area centroid along the pelvic AP (P20–P14) and transverse (P18–P19) directions.(1) (15) [b] | 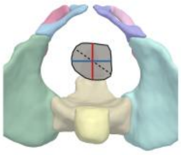 |
| 24 | **Presenting head area; inlet–head area difference; head/inlet area ratio** ($mm^2$; $mm^2$; –)<br>Area of the head cross-section at PIC (red) compared with the inlet area (blue): inlet area − head area, and head area / inlet area. (6) [b] | 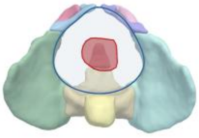 |
| | ***Derived ratios and composite indices*** | |
| 25 | **Inlet AP/TR ratio**<br>Inlet AP diameter / inlet TR diameter (19) (20) | |
| 26 | **Cephalic index (CI)** (%)<br>100 × BPD / OFD (21) | |
| 27 | **Normalised inlet progression** (%)<br>100 × inlet progression / sacrococcygeal straight length[b] | |
| 28 | **Presenting max/BPD ratio**<br>Presenting max diameter / BPD[b] | |
| 29 | **HC/inlet circumference ratio**<br>HC / inlet circumference (12) [a] | |
| 30 | **HC/midpelvic circumference ratio**<br>HC / midpelvic circumference (12) | |
| 31 | **HC/OC ratio**<br>HC / obstetric conjugate (12) [b] | |
| 32 | **Magnin index** (mm)<br>OC + inlet TR diameter (22) | |
| 33 | **CPD index** (mm)<br>min(inlet AP, ISD) − BPD (23) (24) | |
| 34 | **Cephalopelvic index difference (CID)** (mm)<br>(OC + ISD) / 2 − BPD (25) | |
| 35 | **Fetal–pelvic index* (FPI*)**[c] (mm)<br>(HC − inlet circumference) + (HC − midpelvic circumference) (10) [a] | |

*Landmarks:* P## = pelvic landmark and H## = fetal-head landmark, numbered as in the segmentation and landmark annotation protocol figure; numbers drawn in the illustrations are these landmark numbers without the prefix. All distances are 3D Euclidean distances between landmark coordinates unless stated; splines are smooth interpolating curves through the listed landmarks.

*Illustrations:* bones and fetal head are shown in their segmentation label colours. Red lines and surfaces mark the primary measurement; blue marks the paired or secondary measurement (left side, midpelvic plane, transverse chord or the OFD/BPD axes of HC); dashed lines mark the straight-line or maximal counterpart; black dots are landmarks; the orange dot is the fetal-head leading point. Pelvic measurements follow MRI pelvimetry conventions (26) (3) .

*Sources:* bracketed numbers after each definition cite the literature, guideline or textbook that defines or standardises the measurement. [a]Adapted from the cited definition for 3D landmark-based MRI. [b]Defined for this protocol; the cited source gives the underlying concept. [c]Abdominal circumference is not available from the MRI field of view, so HC replaces the original fetal abdominal term.

*Abbreviations:* AoP, angle of progression; AP, anteroposterior; BPD, biparietal diameter; CI, cephalic index; CID, cephalopelvic index of diameter; CPD, cephalopelvic disproportion; FPI, fetal–pelvic index; HC, head circumference; ISD, interspinous diameter; ITD, intertuberous diameter; MPC, midpelvic plane; MVD, mentovertical diameter; OA, occiput anterior; OC, obstetric conjugate; OFD, occipitofrontal diameter; PIC, pelvic inlet plane; SOBD, suboccipitobregmatic diameter; TR, transverse; ROA/ROT/ROP and LOA/LOT/LOP, right and left occiput anterior/transverse/posterior; OP, occiput posterior.

**Supplementary Table S2.** Agreement between automated and reference biometry for all measurements on the 40 test cases. Bias = mean of (automated − reference); LoA = Bland–Altman 95% limits of agreement; MAE = mean absolute error; Rel. error = median absolute error relative to the reference value; ICC = intraclass correlation coefficient (absolute agreement, single measurement). Relative errors are not reported for signed or difference-based quantities, and ICC is not reported for occiput rotation (circular). Abbreviations as in Table S1.

| Measurement | Unit | Reference (mean ± SD) | Bias [95% LoA] | MAE | Rel. error (%) | ICC |
|---|---|---|---|---|---|---|
| *Maternal pelvis* | | | | | | |
| Inlet AP diameter | mm | 135.0 ± 8.3 | −1.6 [−7.0, 3.8] | 2.7 | 1.8 | 0.92 |
| Inlet transverse diameter | mm | 140.0 ± 8.1 | −1.4 [−4.8, 2.0] | 1.8 | 1.0 | 0.96 |
| Midpelvic AP diameter | mm | 126.4 ± 8.3 | 4.8 [0.0, 9.6] | 4.9 | 3.8 | 0.82 |
| Interspinous diameter | mm | 123.5 ± 6.6 | −1.7 [−7.5, 4.2] | 2.7 | 1.6 | 0.87 |
| Obstetric conjugate | mm | 136.5 ± 8.2 | 0.3 [−6.3, 6.8] | 2.6 | 1.7 | 0.91 |
| Intertuberous diameter | mm | 119.2 ± 7.3 | −7.6 [−21.0, 5.9] | 8.2 | 4.8 | 0.32 |
| Right iliopectineal length | mm | 152.7 ± 7.1 | 3.9 [−3.1, 10.9] | 4.4 | 2.7 | 0.78 |
| Left iliopectineal length | mm | 162.2 ± 7.1 | 1.4 [−4.5, 7.3] | 2.4 | 1.3 | 0.90 |
| Sacral straight length | mm | 102.0 ± 6.5 | 2.9 [−5.8, 11.5] | 4.2 | 4.0 | 0.68 |
| Sacrococcygeal straight length | mm | 122.3 ± 9.0 | 1.3 [−6.0, 8.6] | 3.0 | 2.1 | 0.89 |
| Coccygeal straight length | mm | 34.2 ± 5.6 | 4.2 [−4.4, 12.8] | 5.0 | 11.0 | 0.55 |
| Sacral curved length | mm | 111.8 ± 6.1 | 1.1 [−8.4, 10.5] | 4.2 | 3.7 | 0.69 |
| Sacrococcygeal curved length | mm | 146.4 ± 9.3 | 5.4 [−5.1, 15.8] | 6.4 | 3.6 | 0.71 |
| Sacrococcygeal angle | deg | 119.6 ± 9.6 | −8.5 [−18.0, 0.9] | 8.6 | 7.4 | 0.63 |
| Subpubic angle | deg | 97.2 ± 5.0 | −8.1 [−16.0, −0.3] | 8.2 | 9.4 | 0.26 |
| Inlet circumference | mm | 443.3 ± 18.6 | −3.6 [−10.5, 3.3] | 4.0 | 0.8 | 0.96 |
| Midpelvic circumference | mm | 402.0 ± 17.3 | 7.1 [−6.8, 21.1] | 8.1 | 1.7 | 0.84 |
| Inlet AP/transverse ratio | – | 0.966 ± 0.074 | −0.002 [−0.048, 0.044] | 0.018 | 1.4 | 0.94 |
| Inlet area | $mm^2$ | 14367 ± 1242 | 159 [−321, 639] | 237 | 1.6 | 0.97 |
| *Fetal head* | | | | | | |
| OFD | mm | 110.9 ± 4.9 | 1.0 [−2.3, 4.4] | 1.5 | 1.2 | 0.91 |
| BPD | mm | 93.0 ± 3.6 | 1.3 [−0.9, 3.6] | 1.4 | 1.5 | 0.89 |
| Mentovertical diameter | mm | 128.8 ± 5.5 | −0.8 [−5.7, 4.0] | 1.9 | 1.1 | 0.86 |
| Suboccipitobregmatic diameter | mm | 99.1 ± 4.3 | 2.9 [0.0, 5.7] | 2.9 | 2.9 | 0.75 |
| HC | mm | 321.1 ± 12.3 | 3.7 [−3.5, 10.9] | 4.4 | 1.3 | 0.90 |
| Cephalic index (CI) | % | 83.9 ± 3.0 | 0.4 [−2.4, 3.2] | 1.1 | 1.1 | 0.88 |
| *Fetal head relative to the pelvis* | | | | | | |
| Inlet progression | mm | 29.8 ± 14.4 | 1.3 [−2.4, 5.1] | 1.9 | – | 0.99 |
| Midpelvic progression | mm | −28.6 ± 12.2 | 2.5 [−4.3, 9.4] | 3.5 | – | 0.94 |
| Pubic distance | mm | 76.9 ± 8.6 | 0.9 [−11.1, 12.8] | 4.7 | 5.5 | 0.77 |
| Angle of progression | deg | 82.9 ± 10.6 | 3.3 [−3.3, 9.9] | 4.1 | 4.9 | 0.91 |
| Occiput rotation | deg | – | 2.1 [−2.2, 6.4] | 2.5 | – | – |
| Normalised inlet progression | % | 24.3 ± 11.1 | 0.9 [−2.0, 3.7] | 1.3 | – | 0.99 |
| Presenting max diameter | mm | 94.5 ± 15.0 | 0.7 [−5.9, 7.3] | 2.4 | 1.9 | 0.97 |
| Presenting AP diameter | mm | 86.5 ± 17.3 | 1.4 [−4.7, 7.6] | 2.5 | 1.9 | 0.98 |
| Presenting transverse diameter | mm | 89.6 ± 13.8 | 0.8 [−6.3, 7.8] | 2.5 | 2.1 | 0.96 |
| Presenting head area | $mm^2$ | 6310 ± 1871 | 132 [−495, 760] | 264 | 3.8 | 0.98 |
| Inlet–head area difference | $mm^2$ | 8057 ± 1822 | 27 [−688, 741] | 286 | – | 0.98 |
| Head/inlet area ratio | – | 0.438 ± 0.126 | 0.005 [−0.042, 0.052] | 0.018 | 3.2 | 0.98 |
| Presenting max/BPD ratio | – | 1.018 ± 0.169 | −0.007 [−0.083, 0.069] | 0.027 | 1.5 | 0.97 |
| HC/IC ratio | – | 0.725 ± 0.038 | 0.015 [−0.004, 0.033] | 0.015 | 2.0 | 0.90 |
| HC/MC ratio | – | 0.800 ± 0.044 | −0.005 [−0.039, 0.030] | 0.014 | 1.4 | 0.91 |
| *Literature indices* | | | | | | |
| FPI[*] | mm | −203.2 ± 38.4 | 3.9 [−16.5, 24.3] | 9.1 | – | 0.96 |
| Magnin index | mm | 276.5 ± 12.2 | −1.1 [−8.4, 6.1] | 3.2 | 1.1 | 0.95 |
| HC/OC ratio | – | 2.361 ± 0.182 | 0.020 [−0.124, 0.163] | 0.061 | 2.5 | 0.90 |
| CPD index | mm | 29.8 ± 6.3 | −3.0 [−9.4, 3.5] | 3.6 | – | 0.76 |
| CID | mm | 36.9 ± 6.8 | −2.0 [−8.2, 4.1] | 3.0 | – | 0.83 |

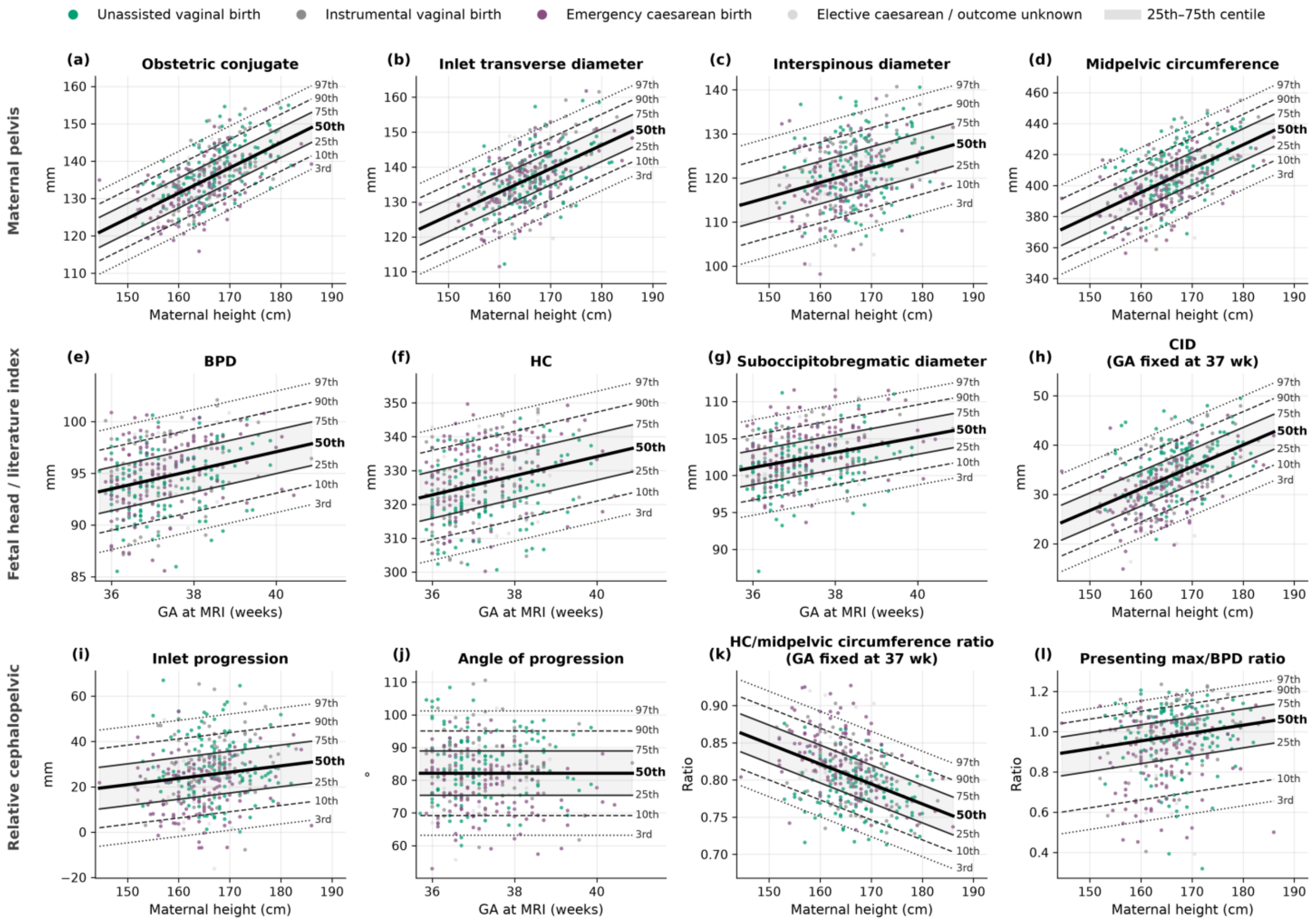


**Supplementary Fig. S2.** Normative reference models for selected measurements, fitted on the pipeline measurements of the first scan of each of the 367 subjects. Lines show the 3rd, 10th, 25th, 50th (bold), 75th, 90th and 97th centiles as a function of the predictor selected by the Akaike information criterion (maternal height or gestational age at MRI. For measurements whose selected model includes both predictors (h, k), centiles are shown at a gestational age of 37 weeks; no predictor was selected for the angle of progression (j). Centiles for the presenting maximum/BPD ratio (l) are derived from the empirical residual distribution ($n = 359$). (a–d) Maternal pelvis; (e–h) fetal head and literature index; (i–l) relative cephalopelvic measurements. Points show individual subjects, coloured by mode of birth for descriptive purposes only. BPD = biparietal diameter; CID = cephalopelvic index of diameter; GA = gestational age; HC = head circumference.

a.

**Cephalopelvic biometry** Home Pelvimetry Fetal head **Relative** Quality control

### Relative cephalopelvic assessment - Subject ID

Fetal head and maternal pelvis together. The leading point is the most descended point of the fetal head (labels 10-15) relative to the inlet plane; progression is positive below a plane.

#### Slices

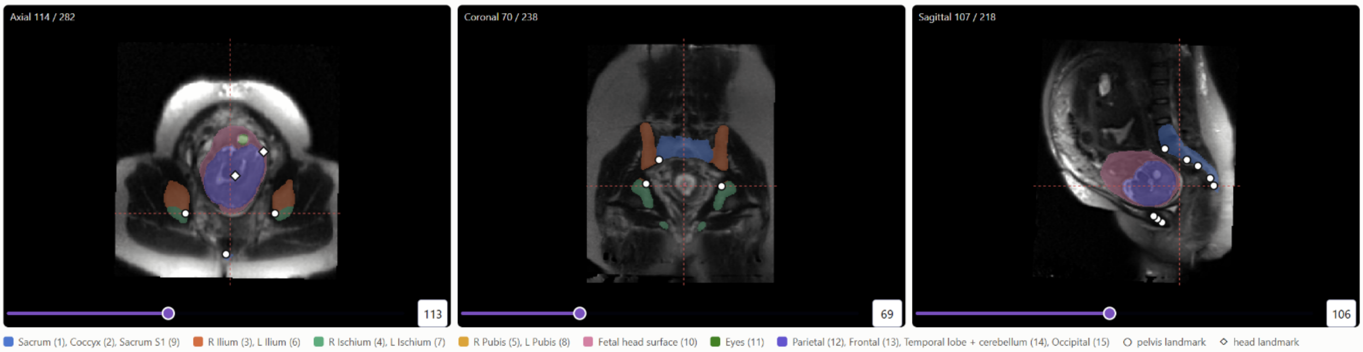


Landmarks are shown on slices within 6 mm of them. Click a panel to move the others there; scroll to zoom, drag to pan.

b.

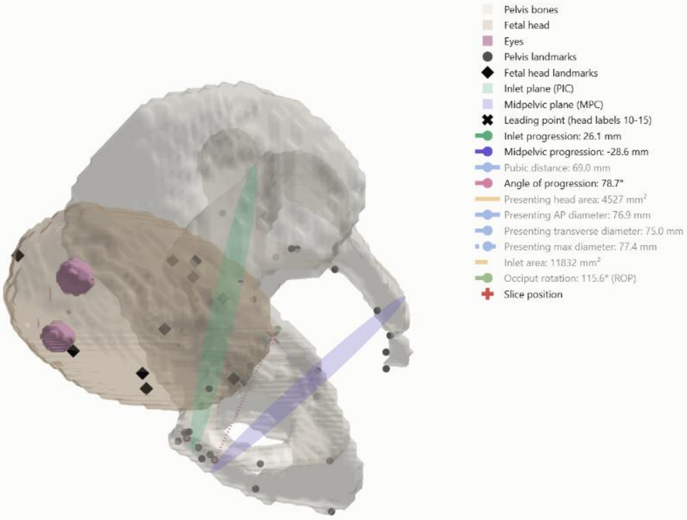


#### Measurements

Select a row to show its geometry in 3-D and highlight its reference chart below. Toggle overlays in the 3-D legend.

| Measurement | Value | Expected | z | Centile | Reference range | Note | |
|---|---|---|---|---|---|---|---|
| Inlet progression | 26.1 mm | 24.0 | 0.16 | 56 | ✓ Within reference range | 5th-95th percentile | Chart |
| Midpelvic progression | -28.6 mm | -31.0 | 0.20 | 58 | ✓ Within reference range | 5th-95th percentile | Chart |
| Pubic distance | 69.0 mm | 75.4 | -0.83 | 20 | ✓ Within reference range | 5th-95th percentile | Chart |
| Angle of progression | 78.7 ° | 82.2 | -0.35 | 36 | ✓ Within reference range | 5th-95th percentile | Chart |
| Occiput rotation | 115.6 ° | | | | – Reported only | Circular angle: reported without normative centile | |
| Normalised inlet progression | 22.8 % | 20.6 | 0.20 | 58 | ✓ Within reference range | 5th-95th percentile | Chart |
| Presenting max diameter | 77.4 mm | 86.7 | -0.72 | 23 | ✓ Within reference range | 5th-95th percentile | Chart |
| Presenting AP diameter | 76.9 mm | 80.4 | -0.44 | 33 | ✓ Within reference range | 5th-95th percentile | Chart |
| Presenting transverse diameter | 75.0 mm | 82.8 | -0.70 | 24 | ✓ Within reference range | 5th-95th percentile | Chart |
| Presenting head area | 4527.3 $mm^2$ | 5455.6 | -0.58 | 28 | ✓ Within reference range | 5th-95th percentile | Chart |
| Inlet-head area difference | 7304.8 $mm^2$ | 8047.2 | -0.30 | 38 | ✓ Within reference range | 5th-95th percentile | Chart |
| Head/inlet area ratio | 0.38 | 0.4 | -0.37 | 35 | ✓ Within reference range | 5th-95th percentile | Chart |
| Presenting max/BPD ratio | 0.90 | 0.9 | -0.32 | 37 | ✓ Within reference range | 5th-95th percentile | Chart |
| HC/inlet circumference [illegible] | 0.75 | 0.8 | -0.55 | 29 | ✓ Within reference range | 5th-95th percentile | Chart |

c.

#### Reference charts

Normative centiles (MiBirth cohort, n=367) over each model's fitted predictor range; the dot is this patient.

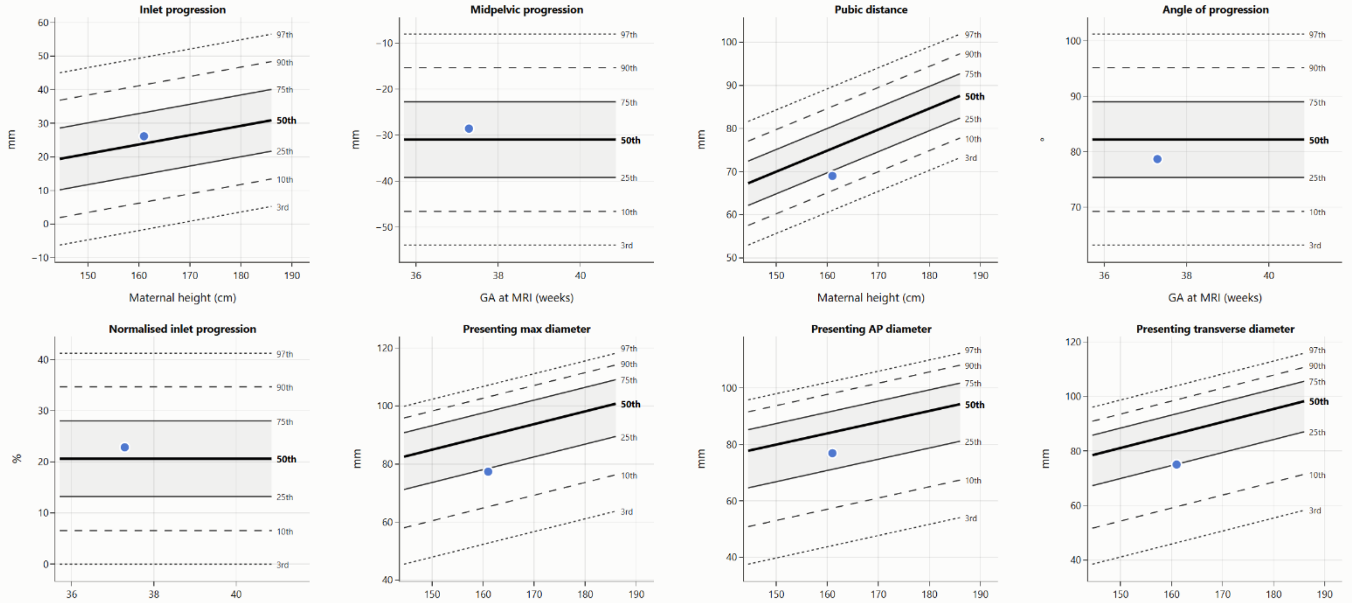

d.

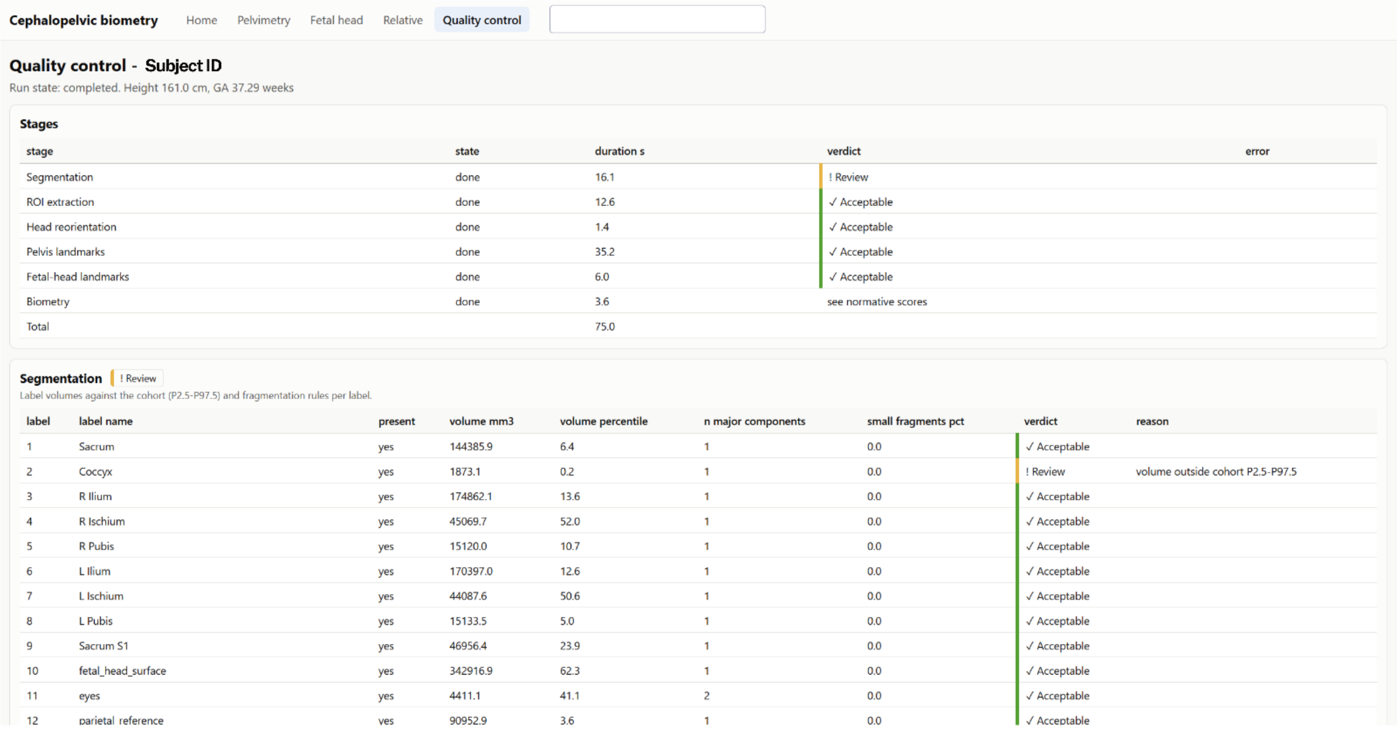

**Cephalopelvic biometry** Home Pelvimetry Fetal head Relative **Quality control**

**Quality control - Subject ID**

Run state: completed. Height 161.0 cm, GA 37.29 weeks

**Stages**

| stage | state | duration s | verdict | error |
|---|---|---|---|---|
| Segmentation | done | 16.1 | ! Review | |
| ROI extraction | done | 12.6 | ✓ Acceptable | |
| Head reorientation | done | 1.4 | ✓ Acceptable | |
| Pelvis landmarks | done | 35.2 | ✓ Acceptable | |
| Fetal-head landmarks | done | 6.0 | ✓ Acceptable | |
| Biometry | done | 3.6 | see normative scores | |
| Total | | 75.0 | | |

**Segmentation** ! Review

Label volumes against the cohort (P2.5-P97.5) and fragmentation rules per label.

| label | label name | present | volume mm3 | volume percentile | n major components | small fragments pct | verdict | reason |
|---|---|---|---|---|---|---|---|---|
| 1 | Sacrum | yes | 144385.9 | 6.4 | 1 | 0.0 | ✓ Acceptable | |
| 2 | Coccyx | yes | 1873.1 | 0.2 | 1 | 0.0 | ! Review | volume outside cohort P2.5-P97.5 |
| 3 | R Ilium | yes | 174862.1 | 13.6 | 1 | 0.0 | ✓ Acceptable | |
| 4 | R Ischium | yes | 45069.7 | 52.0 | 1 | 0.0 | ✓ Acceptable | |
| 5 | R Pubis | yes | 15120.0 | 10.7 | 1 | 0.0 | ✓ Acceptable | |
| 6 | L Ilium | yes | 170397.0 | 12.6 | 1 | 0.0 | ✓ Acceptable | |
| 7 | L Ischium | yes | 44087.6 | 50.6 | 1 | 0.0 | ✓ Acceptable | |
| 8 | L Pubis | yes | 15133.5 | 5.0 | 1 | 0.0 | ✓ Acceptable | |
| 9 | Sacrum S1 | yes | 46956.4 | 23.9 | 1 | 0.0 | ✓ Acceptable | |
| 10 | fetal_head_surface | yes | 342916.9 | 62.3 | 1 | 0.0 | ✓ Acceptable | |
| 11 | eyes | yes | 4411.1 | 41.1 | 2 | 0.0 | ✓ Acceptable | |
| 12 | parietal_reference | yes | 90952.9 | 3.6 | 1 | 0.0 | ✓ Acceptable | |

**Supplementary Fig. S3.** Research interface for inspecting the pipeline outputs, shown for the relative cephalopelvic assessment view of a test case. (a) Linked orthogonal slice viewer showing the reconstructed T2-weighted image with the 15-label segmentation and the pelvic (circles) and fetal-head (diamonds) landmarks overlaid. Selecting a position in one panel updates the others. (b) Interactive 3D view of the segmented pelvis and fetal head with the landmarks, the inlet and midpelvic planes, the leading point and the geometry of each relative measurement (left), and the measurement table (right). The table lists each value with its expected value, z-score, centile and reference-range category. Selecting a row displays the measurement in the 3D view and highlights its reference chart. (c) Normative reference charts showing the case (blue dot) against the centile curves fitted on the MiBirth reference cohort ($n = 367$). The pelvimetry and fetal-head views follow the same layout. (d) Quality-control view of the research interface for a test case. A summary table lists each pipeline stage with its run state, processing time and QC verdict, followed by the detailed checks of each stage with the reason for any flag (segmentation shown).
